# ASTRID: An Atlas-Guided Brain Foundation Model with Shared-Token Representation and Intermodal Disentanglement

**DOI:** 10.64898/2026.12.10.26370188

**Authors:** ZunHyan Rieu, ByungHyug Choi, Kyungsung Lee, Junsik Seo, GiHa Ryu, Yoonjung Woo, Soobeen Moon, Eosu Kim, Min Soo Byun, Jun-Young Lee

## Abstract

Brain magnetic resonance imaging (MRI) is acquired routinely in older adults, and much of its clinical value lies in the size, shape and signal of specific anatomical structures. Most brain MRI foundation models, however, follow natural-image practice and summarize a scan without explicit reference to its anatomy. Here we present ASTRID, a 39-million-parameter network that reads the T1-weighted and fluid-attenuated inversion recovery images of a visit in a common template space. It is trained to reconstruct hidden image regions, translate between contrasts and reproduce automated segmentations of 48 brain regions and white matter hyperintensities (WMH). Each scan becomes a regional anatomy-indexed embedding that combines learned regional features with regional volumes and intensities; linear models predict clinical variables from it. In two external cohorts unseen in pretraining, a research cohort of ageing and Alzheimer’s disease and a memory clinic, the frozen embedding scored higher than all five comparators from four foundation models on 22 of 24 main downstream tasks, with a 95% confidence interval of the difference excluding zero on 17; on the other two, no comparator scored higher with a confidence interval excluding zero. From structural MRI alone, it predicted amyloid positivity on positron emission tomography with an area under the receiver operating characteristic curve of 0.89 in the research cohort and 0.75 in the memory clinic, where it also predicted radiologist-assigned WMH grades better than every comparator. As the embedding is regional anatomy-indexed, its predictions could be related to brain structures, such as the hippocampus for diagnosis and the cerebral white matter for WMH grades, and regional patterns agreed between cohorts for tasks evaluated in both. Anatomically organized embeddings may offer an interpretable basis for using routine brain imaging in ageing.

## Introduction

Structural brain magnetic resonance imaging (MRI) is acquired routinely in older adults, from memory clinics to ageing research, and much of its clinical value is regional: hippocampal atrophy signals Alzheimer’s disease, cortical thinning tracks neurodegeneration and white matter hyperintensities mark small vessel disease, each in a specific structure a few millimetres in size [1, 2]. The field has therefore long quantified the brain through anatomy, and segmentation pipelines such as FreeSurfer turn each scan into regional volumes and thicknesses that remain the common language of clinical neuroimaging [3, 4]. Deep learning has since produced accurate single-task models, for example for dementia or for brain age, whose gap from chronological age has been proposed as a biomarker of brain ageing [5], but each model is typically trained on its own labelled cohort [6]. This requirement is a practical limitation in ageing research, where clinically important labels, such as amyloid status, detailed neuropsychological scores or follow-up outcomes, are often available for only several hundred individuals in a single cohort [7–10].

Foundation models reduce this dependence on labels by learning one representation from unlabelled data, which is then adapted to many tasks [11]. Brain MRI foundation models have largely adopted the pretraining objectives of natural-image models. Some match augmented views of a scan by contrastive learning [10, 12, 13], some reconstruct or predict masked parts of the image [14–19] and others rely on self-distillation [20, 21]. In most of these models a scan is summarized globally, by an average of patch tokens or by a single class token.

This design fits brain MRI imperfectly. The objective gives the network no explicit reason to learn where structures are, since masked patches can be reconstructed from local texture and global shape. A global summary of the scan, in turn, discards location. Such a summary mixes where a change occurs with how large the change is, so a prediction cannot readily be traced to particular structures. Most models also encode each contrast separately or fuse contrasts only at the input, leaving largely unused the fact that the T1-weighted (T1w) and fluid-attenuated inversion recovery (FLAIR) images of a visit show the same brain. Earlier models have used anatomy or multiple contrasts to choose which regions to mask [18], to reconstruct one contrast from another [17] or as the downstream task [16]. To our knowledge, in none of these models does anatomy define both what the network predicts and the coordinates of the scan-level representation. Here we present ASTRID (Atlas-guided Shared-Token Representation with Intermodal Disentanglement), a brain MRI foundation model. The name lists four design principles suited to structural brain MRI and to its clinical use. The first is *atlas guidance*. Alongside two self-supervised objectives, the reconstruction of hidden image regions and the prediction of the other contrast, ASTRID is trained to reproduce automated segmentations of 48 brain regions and of white matter lesions (white matter hyperintensities), and summarizes each scan through its own predicted segmentation. *Shared tokens* rest on two correspondences. A position in template space denotes approximately the same anatomical location in every individual, so the transformer operates on tokens anchored in template space. The T1w and FLAIR images of a visit show the same brain, so one set of weights reads each contrast in a separate pass. Within each pass, the network’s features are spatially averaged within each predicted region into one region token. The *representation* of a scan is a single embedding, computed once with the network frozen and reused for every clinical question, as is needed where one scan must serve many questions with few labels. The embedding combines the region tokens with the volume and image intensity of each region and of blocks of white matter, and with a global vector. When both contrasts of a visit are available, the embeddings of the T1w and FLAIR passes are concatenated. Finally, the pretraining is designed to encourage *intermodal disentanglement*, here between two MRI contrasts. The T1w and FLAIR images of a visit must yield the same regions and lesions, and each image must predict the other. These requirements favour the separation of contrast-specific appearance from the shared anatomy.

We pretrained ASTRID on the training split of an internal dataset drawn from two North American research cohorts and a Korean hospital. To measure what the embedding itself encodes, without task-specific fine-tuning, we kept the network frozen and fitted a linear model, which we call a linear head, on the embedding for each downstream task (linear probing) [10, 22]. Brain MRI differs between scanners, protocols and sites, and the outputs of models and even conventional regional measurements shift from one setting to another [23, 24], so generalization beyond the pretraining data is a central question for brain MRI foundation models [25, 26]. We therefore evaluated ASTRID in two external Korean cohorts, a research cohort of ageing and Alzheimer’s disease (the Korean Brain Aging Study for the Early Diagnosis and Prediction of Alzheimer’s Disease, KBASE) [9] and a memory-clinic cohort (Boramae). Neither cohort contributed any image to pretraining, and the two cohorts differ in recruitment and acquisition. The comparison was against four brain MRI foundation models with released weights, one of which has two backbones (five comparators).

In these cohorts we asked whether the frozen embedding predicts clinical variables better than the comparators, how many labelled individuals it needs, which brain structures carry each prediction and what each contrast contributes. ASTRID scored higher than every comparator on 22 of 24 main downstream tasks, which include diagnosis, global cognition, amyloid positivity on positron emission tomography (PET) and, in the memory clinic, white matter hyperintensity grades assigned by radiologists. The predictions of ASTRID were concentrated in the structures expected from clinical anatomy, such as the hippocampus and the temporal cortex for diagnosis and cognition and the cerebral white matter for the hyperintensity grades.

## Results

The internal dataset comprised 18,279 T1w–FLAIR pairs from 11,759 individuals in two North American research cohorts, the Alzheimer’s Disease Neuroimaging Initiative (ADNI) [7] and the Health and Aging Brain Study–Health Disparities (HABS-HD) [27], and a Korean hospital cohort from Yonsei University Health System (YUHS), spanning 20 scanner models from three vendors and both two-dimensional (2D) and three-dimensional (3D) FLAIR protocols (Supplementary Table 1). Individuals were assigned to training (70%), validation (15%) and test (15%) splits, and ASTRID was pretrained on the pairs of the training individuals (Methods). Every image was processed by one containerized pipeline: the brain was extracted, the FLAIR image was aligned to the T1w image of the same visit, and both were brought to a common template by a single affine transform, without nonlinear deformation, so that the two contrasts of a visit stay aligned and local differences in brain shape, such as regional atrophy and ventricular enlargement, are preserved (Supplementary Fig. 1).

ASTRID reads the T1w and FLAIR images of a visit in separate passes through one network with shared weights; its only contrast-specific parameters are two learned modality vectors (Fig. 1a). The network is a convolutional encoder–decoder in the style of U-Net [28] with a small transformer at its coarsest level, where self-attention relates template-anchored positions across the whole brain (Supplementary Fig. 2). It is trained on four targets. Two are images: the tissue hidden from the encoder, as in masked image modelling [14], and the other contrast of the same visit. Two are segmentations made by existing automated tools, each available for part of the training split: 48 anatomical regions from FastSurfer [29] and white matter lesions, that is, white matter hyperintensities, from LST-AI [30] (Methods). Restoring hidden tissue is intended to teach local anatomy, and predicting the other contrast to tie the two passes of a visit to the brain they share. The segmentation targets require the network to encode where structures are. Two further training-only objectives relate repeat visits of the same individual (Supplementary Fig. 3). The network has 39 million parameters; the training settings, including an augmentation that makes the learned features less sensitive to scanner-dependent intensity non-uniformity, are given in Methods.

**Fig. 1.**
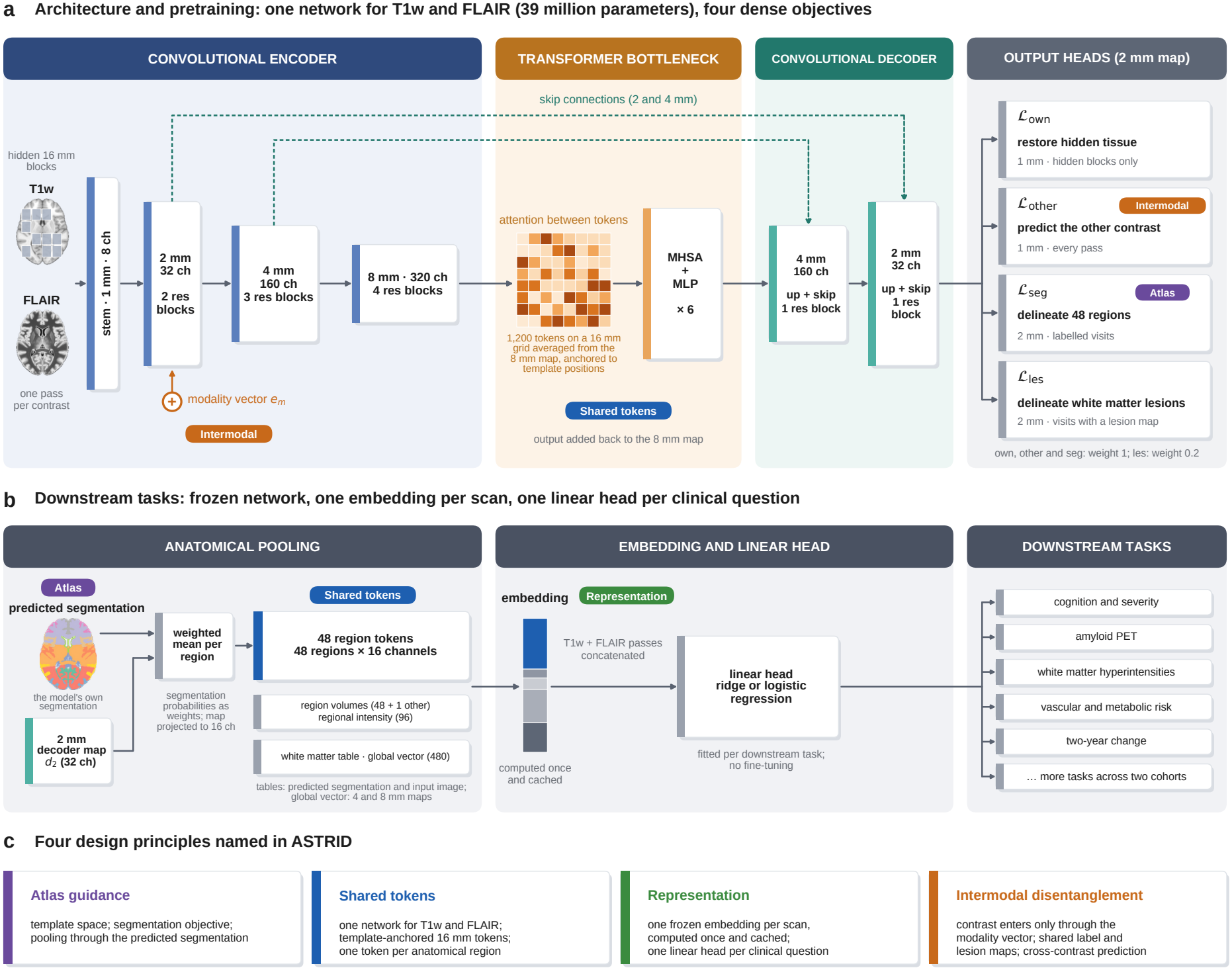
ASTRID: architecture, pretraining and downstream tasks. **a**, A single network processes the T1w and FLAIR images of each visit in separate passes. A convolutional encoder (blue) and decoder (teal), joined by a transformer bottleneck (orange) that operates on 16 mm tokens, are trained with four dense objectives: restoring hidden (masked) blocks of the input image and predicting the other contrast, both at 1 mm, and delineating 48 anatomical regions and white matter lesions, both at 2 mm. The contrast is specified only by a modality vector *e*_*m*_. **b**, With the weights frozen, decoder features are averaged within each region of the model’s own predicted segmentation to form region tokens. These are combined with regional volumes and intensities, a white matter table and a global vector into one embedding per scan, on which a separate linear head is fitted for each downstream task. **c**, The four elements of the name ASTRID, atlas guidance (A), shared tokens (ST), representation (R) and intermodal disentanglement (ID), and how each is implemented; coloured tags in **a** and **b** mark the corresponding components. MHSA, multi-head self-attention; MLP, multilayer perceptron. Brain images are illustrations based on the ICBM 2009c template [31, 32]. Details are given in Supplementary Figs 2 and 3.

After pretraining, the weights are frozen and each scan is summarized as one embedding, which is computed once and cached (Fig. 1b). The embedding is built on the network’s own predicted segmentation and has five blocks: region tokens, which are the learned features averaged within each of the 48 predicted regions; the volume of each region; its image intensity; a white matter table, which records volume and intensity for blocks of cerebral white matter; and a global vector averaged over the whole brain. Every block except the global vector is indexed by anatomical location, which allows predictions to be analysed by brain structure. For each downstream task, a linear head is fitted on the frozen embedding to predict a clinical, cognitive, biomarker or demographic variable, so a new clinical question requires labels and a linear head but no further training of the network. Fig. 1c marks where each of the four design principles named in ASTRID is implemented (Supplementary Methods).

### Two external cohorts of older adults

We evaluated the frozen network in two cohorts that contributed no image to pretraining (Supplementary Table 2; Methods). KBASE is a prospective Korean research cohort of ageing and Alzheimer’s disease in which every participant had amyloid PET [9], and the Boramae cohort comprises older patients of a memory clinic in Seoul. In each cohort, linear heads were fitted on 70% of individuals (398 in KBASE and 1,258 in Boramae) and scored on the remaining 30%, the evaluation individuals (171 and 541).

For every downstream task, a single linear head (ridge or logistic regression) was fitted on frozen features of the T1w and FLAIR images and scored by the coefficient of determination (R^2^; regression tasks) or the area under the receiver operating characteristic curve (AUROC; binary tasks and three-level diagnosis); for regression tasks we also report the mean absolute error (MAE) as a secondary measure. We report 24 main downstream tasks, 13 in KBASE and 11 in Boramae. They cover global cognition and severity, namely diagnosis, the Clinical Dementia Rating sum of boxes (CDR-SB), the Mini-Mental State Examination (MMSE), the total score of the Consortium to Establish a Registry for Alzheimer’s Disease (CERAD) neuropsychological battery and, in one cohort each, activities of daily living on the Blessed Dementia Scale (BDS; KBASE) and dementia aetiology (Boramae); amyloid PET; white matter hyperintensities in Boramae, as the periventricular and deep grades of the Fazekas scale assigned by radiologists and scored as grade 2 or 3 versus grade 1; demographics; and, in KBASE, vascular and metabolic risk factors and two-year change in CDR-SB. Domain-specific cognitive tests (14 in KBASE and 6 in Boramae) and, in Boramae, daily function (2) are reported in the Supplementary Results. The reported tasks were selected from 57 (KBASE) and 29 (Boramae) predefined tasks by uniform rules given in Methods (Supplementary Table 6).

We compared ASTRID with four brain MRI foundation models, each with its authors’ released weights and preprocessing: NeuroVFM [19], BrainIAC [10], BrainMVP [17] and BrainAnytime [18]. BrainMVP was released with U-Net and UniFormer backbones and both were evaluated, giving five comparators (Methods). Every model was evaluated on the same individuals with the same heads and the same scoring. For each task we compared ASTRID with the best comparator, the highest-scoring of the five for that task, and estimated the 95% confidence interval (CI) of the difference from 2,000 paired bootstrap resamples of individuals. We call a difference supported when this CI excluded zero; supported differences are drawn with filled symbols and marked with asterisks in Fig. 2.

**Fig. 2.**
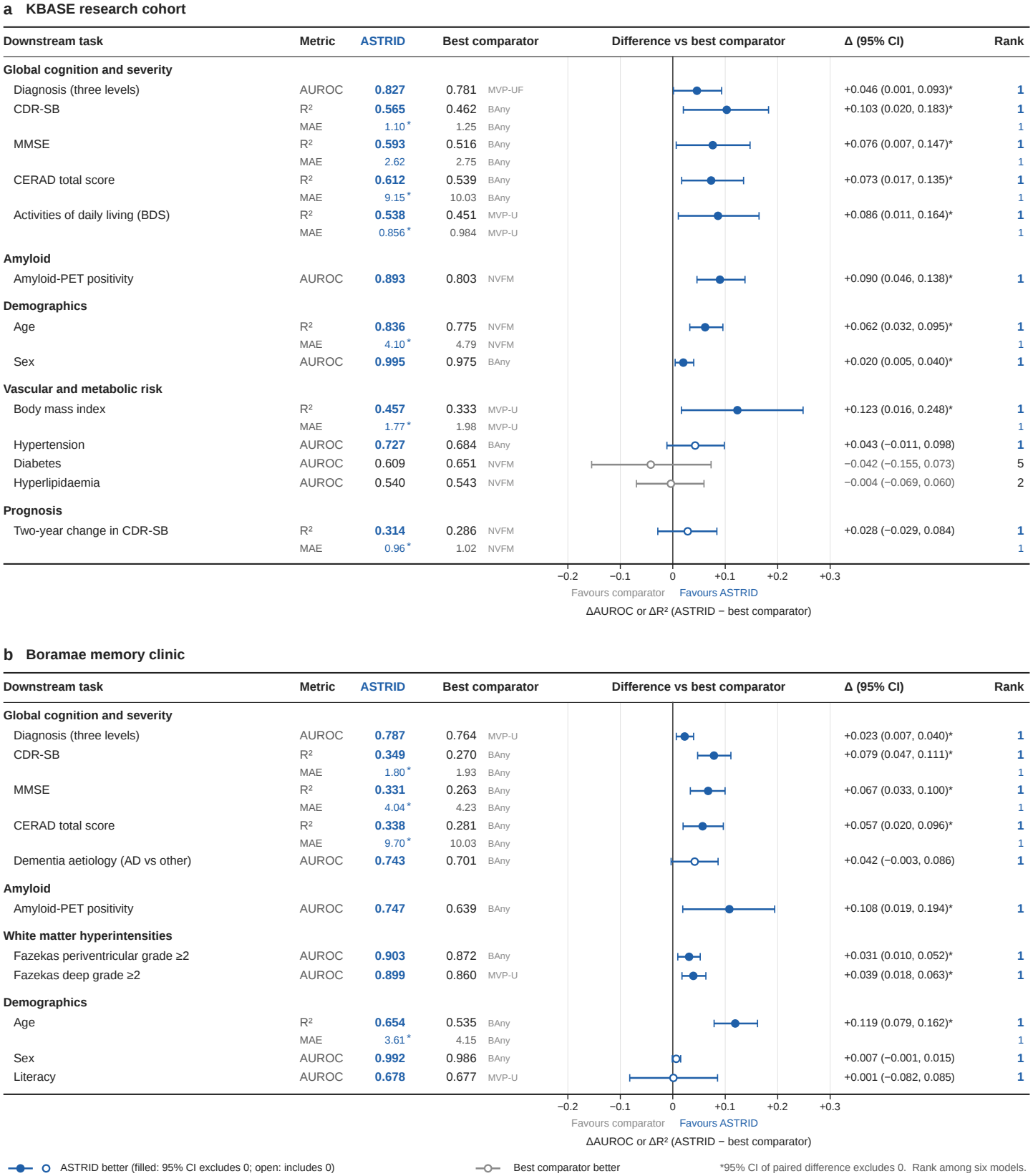
ASTRID against five comparators from four brain MRI foundation models in two external cohorts. **a**, KBASE research cohort. **b**, Boramae memory clinic. Downstream tasks are scored by the area under the receiver operating characteristic curve (AUROC) or, for regression tasks, by the coefficient of determination (R^2^), with the mean absolute error (MAE) in the row beneath. Best comparator, the best of the five on that metric. Symbols and lines, difference in AUROC or R^2^ between ASTRID and the best comparator (ASTRID minus best comparator) with its 95% paired bootstrap confidence interval (CI), also given as Δ (95% CI); blue, ASTRID scored higher; grey, the best comparator scored higher; filled symbols, CI excludes zero. *CI of the paired difference excludes zero (for MAE, the difference in MAE). Rank, rank of ASTRID among the six models on that metric. Diagnosis (three levels) uses the diagnostic groups of each cohort (Methods). AD, Alzheimer’s disease; CDR-SB, Clinical Dementia Rating sum of boxes; BDS, Blessed Dementia Scale; Fazekas periventricular or deep grade ≥2, grade 2 or 3 versus grade 1 of the Fazekas scale; NVFM, NeuroVFM; MVP-U and MVP-UF, BrainMVP with U-Net and UniFormer backbones; BAny, BrainAnytime. Supplementary downstream tasks are shown in Supplementary Fig. 10 and all values in Supplementary Table 3.

### Diagnosis, cognition and amyloid

ASTRID scored higher than all five comparators on 22 of the 24 main downstream tasks, 11 of 13 in KBASE and all 11 in Boramae (Fig. 2; Supplementary Table 3). Its lead over the best comparator was supported on 17 tasks, 9 in KBASE and 8 in Boramae, and on no task was the lead of a comparator over ASTRID supported. Averaged over the tasks of each cohort, ASTRID’s score exceeded that of the best comparator by 0.054 in KBASE and 0.052 in Boramae. The lead was most consistent for global cognition and severity. For the three-level diagnosis, the AUROC was 0.827 in KBASE, against 0.781 for BrainMVP UniFormer, and 0.787 in Boramae, against 0.764 for BrainMVP U-Net. For CDR-SB, MMSE and CERAD total score, ASTRID’s R^2^ exceeded that of the best comparator, BrainAnytime in every case, by 0.07–0.10 in KBASE and by 0.06–0.08 in Boramae, and for activities of daily living in KBASE it was 0.538, against 0.451 for BrainMVP U-Net. All of these differences were supported. For dementia aetiology in Boramae (Alzheimer’s disease versus other causes), ASTRID ranked first without a supported lead (AUROC 0.743 versus 0.701 for BrainAnytime; difference 0.042, 95% CI −0.003 to 0.086).

From structural MRI alone, ASTRID predicted amyloid-PET positivity with an AUROC of 0.893 in KBASE, against 0.803 for the best comparator, NeuroVFM (difference 0.090, 95% CI 0.046–0.138), and of 0.747 in the 134 evaluation individuals of Boramae with amyloid PET, against 0.639 for BrainAnytime (0.108, 0.019–0.194). In Boramae, where radiologists had graded white matter hyperintensities, ASTRID separated grade 2 or 3 from grade 1 better than every comparator for both the periventricular grade (AUROC 0.903 versus 0.872 for BrainAnytime; difference 0.031, 95% CI 0.010–0.052) and the deep grade (0.899 versus 0.860 for BrainMVP U-Net; 0.039, 0.018–0.063).

Among the demographic tasks, age was predicted with a supported lead in both cohorts (R^2^ 0.836 versus 0.775 for NeuroVFM in KBASE and 0.654 versus 0.535 for BrainAnytime in Boramae), and sex was predicted almost perfectly (AUROC 0.995 and 0.992), with a supported lead in KBASE only. Body mass index in KBASE was also predicted better than by any comparator (R^2^ 0.457 versus 0.333 for BrainMVP U-Net; difference 0.123, 95% CI 0.016–0.248). On the remaining tasks the models were closer. ASTRID ranked first without a supported lead for hypertension and two-year change in CDR-SB in KBASE and for literacy in Boramae, and a comparator scored higher on two tasks in KBASE, diabetes (AUROC 0.609 versus 0.651 for NeuroVFM) and hyperlipidaemia (0.540 versus 0.543), neither with a supported difference. On the regression tasks, seven in KBASE and four in Boramae, ASTRID also had the lowest MAE of the six models, with a supported difference on all but MMSE in KBASE; for age, the MAE was 4.10 years in KBASE and 3.61 years in Boramae, against 4.79 and 4.15 years for the best comparator.

A similar pattern was seen for domain-specific cognition (Supplementary Fig. 10; Supplementary Tables 4 and 5). ASTRID scored highest on 11 of 14 cognitive tests in KBASE, with a supported lead for constructional recall only, and on 7 of 8 cognitive and daily-function tasks in Boramae, with a supported lead for word-list immediate recall, word-list delayed recall, constructional recall and both scales of daily function. On no supplementary downstream task was the lead of a comparator supported.

### Label efficiency

Foundation models are particularly useful where labelled data are scarce, as in most memory clinics and ageing cohorts. We therefore refitted each linear head on fewer labelled training individuals: one or five per class (binary tasks and diagnosis) or five (regression tasks), and then 10–100% of them, which we refer to as the share of labels (Methods). In KBASE, ASTRID reached the full-label score of the best comparator with 40% of the labels for diagnosis, amyloid-PET positivity and age (Fig. 3a–c); in Boramae, it did so with 40% of the labels for diagnosis and MMSE and 20% for the deep grade of the Fazekas scale (Fig. 3d–f). With one labelled individual per class, ASTRID’s mean AUROC for diagnosis exceeded that of every comparator in both cohorts (KBASE 0.68 versus 0.64 for the best comparator; Boramae 0.63 versus 0.57). Across the main downstream tasks, ASTRID matched the full-label score of the best comparator with 60% of the labels or fewer on 12 of 13 tasks in KBASE and 10 of 11 in Boramae; it needed all labels for literacy in Boramae and did not reach that score for diabetes in KBASE (Fig. 3h). The KBASE count includes hyperlipidaemia, on which both models scored close to chance: ASTRID’s mean score passed the comparator’s full-label score with 40% of the labels, although its own full-label score was 0.004 lower. Compared at the same share of labels, the median difference from the best comparator in Boramae was 0.051 with 10% of the labels and 0.042 with all labels. In KBASE the difference increased with the share of labels, from a median of 0.017 with 10%, when ASTRID already ranked first on 11 of the 13 tasks, to 0.049 with 20% and 0.062 with all labels (Fig. 3g; Supplementary Fig. 4).

**Fig. 3.**
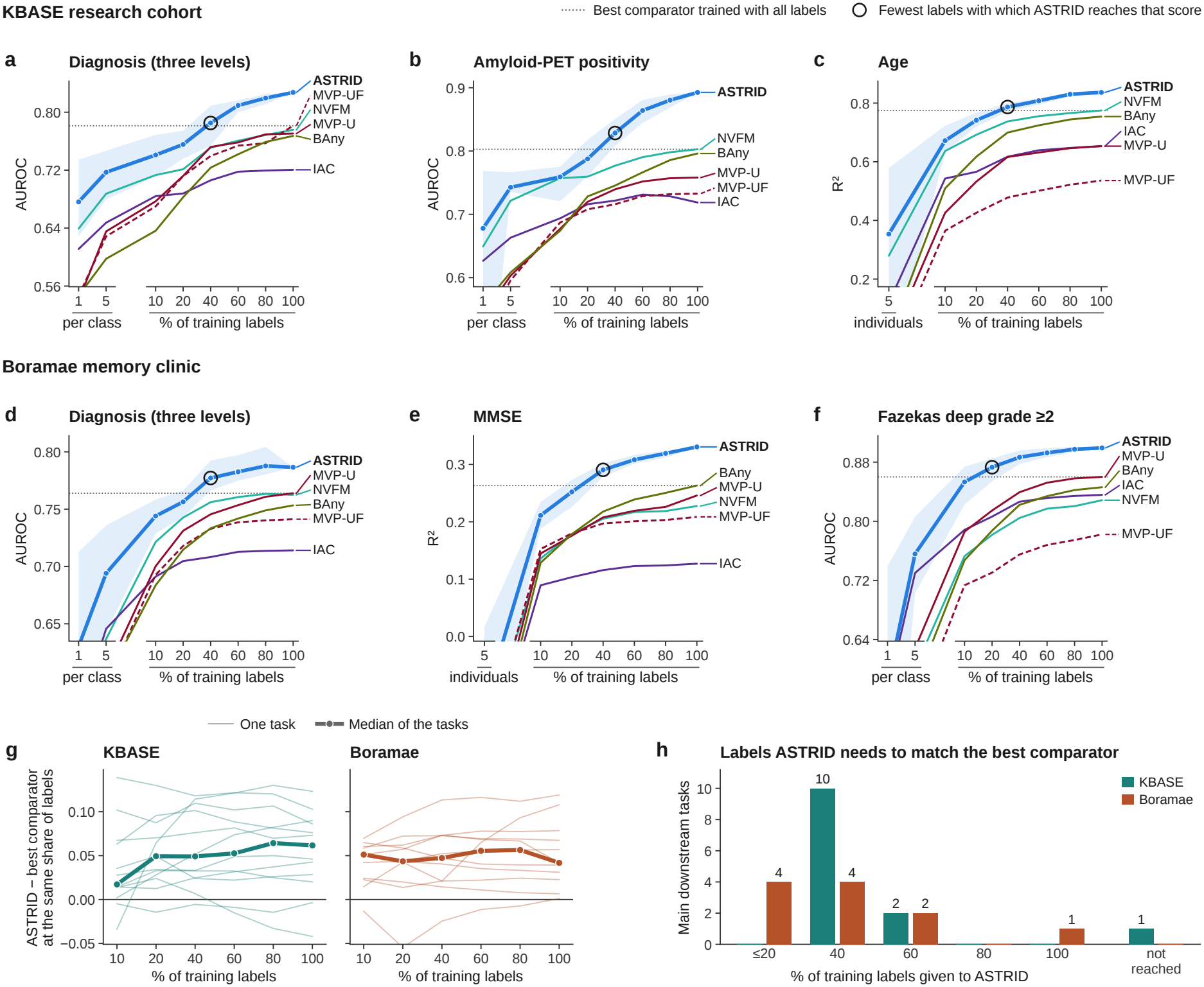
Label efficiency of ASTRID and the comparators. **a**–**f**, Score against the labels used to fit the linear head: one or five individuals per class (five individuals for regression tasks), then 10–100% of the labelled training individuals (the share of labels). Lines, mean of 20 draws; band, 10th–90th percentile of the draws for ASTRID; scores below the axis range are not shown. Dotted line, best comparator trained with all labels; circle, fewest labels with which ASTRID reaches that score. **g**, Difference between ASTRID and the best comparator at the same share of labels, for each main downstream task (thin lines) and their median (thick line). **h**, Main downstream tasks by the smallest share of labels with which ASTRID reaches the best comparator trained with all labels; tasks reached with 10% of the labels are counted with those reached with 20%. NVFM, NeuroVFM; IAC, BrainIAC; MVP-U and MVP-UF, BrainMVP with U-Net and UniFormer backbones; BAny, BrainAnytime. The remaining tasks of Fig. 2 are shown in Supplementary Fig. 4.

### Anatomical basis of the predictions

Because every block of the embedding except the global vector is indexed by anatomical location (Fig. 1b), each prediction can be examined by brain structure. For every main downstream task of both cohorts, we refitted the same linear head on the features of one anatomical structure alone and on all features except those of that structure, with the same individuals and bootstrap resamples as before (Methods). The 23 structures were formed by merging left and right regions and are grouped in Fig. 4d as neocortex, medial temporal structures, deep grey matter, cerebral white matter, ventricles and external cerebrospinal fluid (CSF), and hindbrain. One structure alone recovered most of the full score (Supplementary Fig. 6b), so differences between structures were small and we did not rely on ranks alone. A structure was taken to stand out for a task when its score exceeded the average of the 23 structures with a supported difference.

**Fig. 4.**
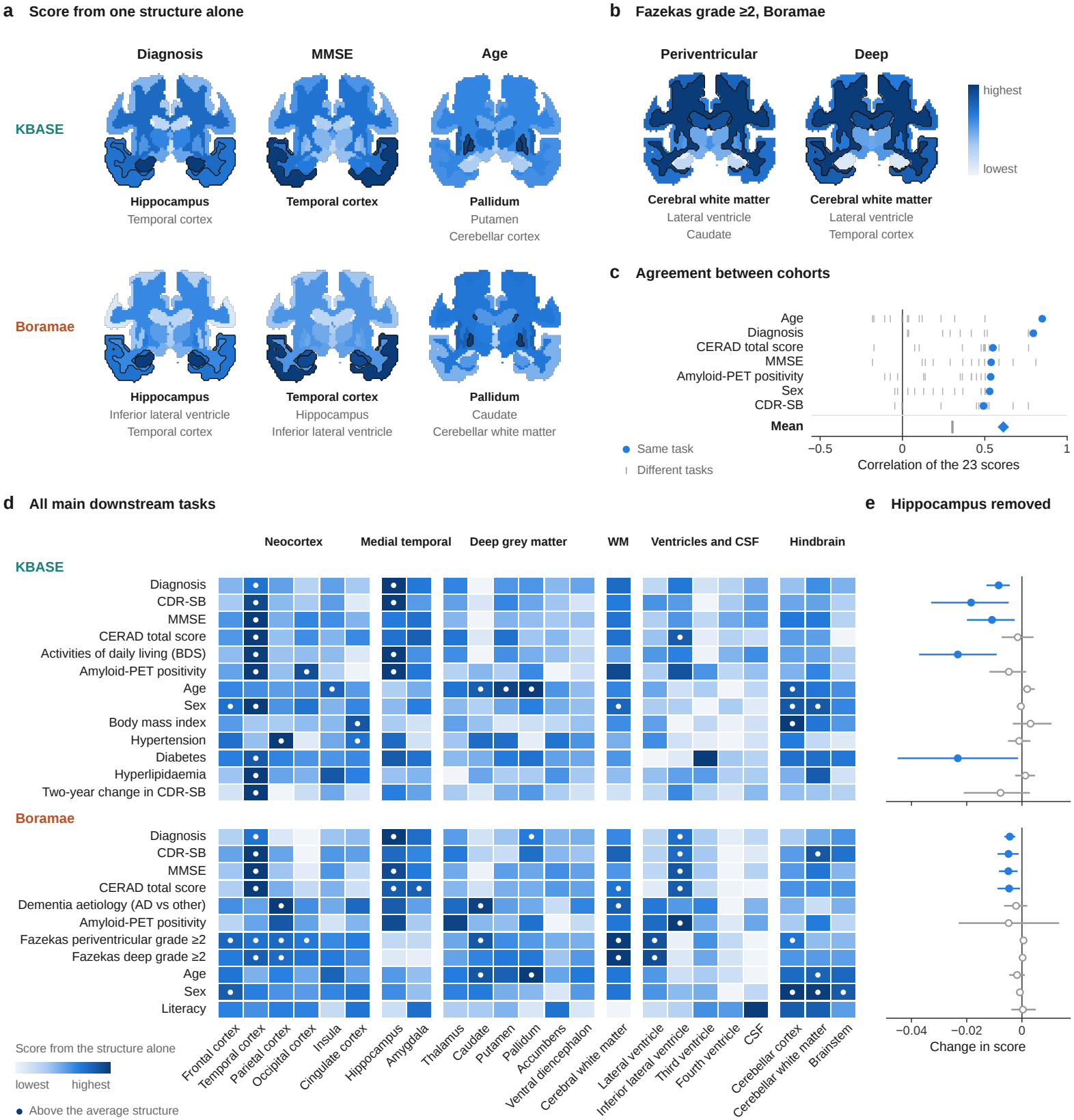
Regional contributions to clinical predictions in the two cohorts. **a**, Score of the linear head refitted on one of 23 anatomical structures alone, drawn on a coronal section through the hippocampus and shaded within each map from the lowest to the highest structure. Outlined and named, structures whose score is above the average structure (up to three; bold, the best). **b**, As **a**, for the periventricular and deep grades of the Fazekas scale assigned by radiologists. **c**, Rank correlation between the cohorts of the 23 single-structure scores, for the same task and for each pair of different tasks. **d**, All main downstream tasks, shaded as in **a**; dots, above the average structure. **e**, Change in score when the hippocampus is removed from the embedding; lines, 95% bootstrap CIs; filled symbols, CI excludes zero. Sections show the most frequent ASTRID region at each position; image left is the participant’s right. AD, Alzheimer’s disease; BDS, Blessed Dementia Scale; CDR-SB, Clinical Dementia Rating sum of boxes; WM, cerebral white matter. Supplementary downstream tasks are shown in Supplementary Fig. 5.

Predictions of cognitive impairment were concentrated in the medial temporal lobe and the temporal cortex in both cohorts (Fig. 4a,d). The hippocampus was the best single structure for diagnosis in KBASE and in Boramae (AUROC 0.826 and 0.784 from the hippocampus alone, against 0.827 and 0.787 with the full embedding), and it remained the best in 86% and 85% of bootstrap resamples. The temporal cortex stood out for CDR-SB, MMSE and CERAD total score in both cohorts, accompanied in five of the six cohort–task pairs by the hippocampus or by the inferior lateral ventricle (the inferior horn of the lateral ventricle, which borders the hippocampus). Amyloid-PET positivity also drew on temporal-lobe structures, although not on the same ones in the two cohorts: the temporal cortex and hippocampus, together with the occipital cortex, in KBASE, and the inferior lateral ventricle in Boramae, where the hippocampus ranked third. Age and sex had profiles of their own. For age, the pallidum and caudate stood out in both cohorts, together with the putamen, cerebellar cortex and insula in KBASE and the cerebellar white matter in Boramae. For sex, the cerebellar cortex, cerebellar white matter and frontal cortex stood out in both cohorts, together with the temporal cortex and cerebral white matter in KBASE and the brainstem in Boramae.

These regional profiles agreed between the cohorts (Fig. 4c). For the seven main downstream tasks shared by the cohorts, the rank correlation between the 23 single-structure scores of KBASE and those of Boramae averaged 0.61 for the same task (range 0.49–0.85) and 0.30 for different tasks; of the 5,040 ways of pairing the seven tasks between the cohorts, 5 gave a mean correlation as high as the correct pairing.

A single-structure score includes information that other structures share, whereas removing a structure tests what it alone contributes (Fig. 4e). Removing the hippocampus lowered the score for diagnosis, CDR-SB and MMSE in both cohorts, for activities of daily living (−0.023, 95% CI −0.037 to −0.009) and diabetes in KBASE (a task whose regional pattern we do not interpret; see below) and for CERAD total score in Boramae; it did not change the score for age, sex or either grade of the Fazekas scale. The losses were small, at most 0.023, because information was shared widely among structures: removal lowered the score in 19 of 299 task–structure pairs in KBASE and 31 of 253 in Boramae (Supplementary Fig. 6c; Supplementary Fig. 5).

The grades of the Fazekas scale offered a check on the analysis, because radiologists assign them from the extent of white matter hyperintensity and their information should therefore lie in the white matter and around the ventricles. In Boramae, the cerebral white matter was the best single structure for both grades (AUROC 0.912 for the periventricular and 0.889 for the deep grade from the cerebral white matter alone, against 0.903 and 0.899 with the full embedding), followed by the lateral ventricle, whereas the hippocampus ranked 19th and 21st of the 23 structures (Fig. 4b).

The embedding carried more than regional volume (Supplementary Fig. 6a). With the head fitted on the regional volumes of the 23 structures alone, diagnosis was predicted as well as with the full embedding in both cohorts (difference in AUROC −0.013, 95% CI −0.047 to 0.019, in KBASE and 0.000, −0.015 to 0.014, in Boramae). Amyloid-PET positivity in KBASE (AUROC 0.819 against 0.893; difference −0.073, 95% CI −0.119 to −0.029) and the periventricular and deep grades of the Fazekas scale in Boramae (−0.067, −0.096 to −0.040, and −0.072, −0.101 to −0.044) were predicted less well from volumes alone. Body mass index, in contrast, was predicted by regional image intensities (R^2^ 0.49) but not by regional volumes (R^2^ −0.01). For diabetes, hyperlipidaemia and literacy, the image added little or nothing to age and sex (AUROC 0.609 against 0.602, 0.540 against 0.599 and 0.678 against 0.709 for age and sex alone), and we do not interpret their regional patterns.

To examine all models in the same way, we also computed voxel-wise attribution maps of each model’s linear head with expected gradients [33], which show the parts of the image on which each head draws for MMSE, amyloid-PET positivity and body mass index (Supplementary Fig. 7; Methods). Finally, we examined the main axes of variation of the embedding itself, before any head was fitted (Supplementary Fig. 8). Across 1,147 KBASE visits, the first principal component of the embedding, which held 33% of its variance, followed age. When the part of the embedding explained by age, age squared and sex was removed, the first remaining component followed cognitive impairment instead: along it, visits shifted from cognitively normal through amnestic mild cognitive impairment to Alzheimer’s disease dementia and from amyloid-PET-negative to amyloid-PET-positive, CDR-SB rose and MMSE and CERAD total score fell, whereas age and acquisition site showed no gradient. Apart from age and sex, no label was used to find these axes.

### Performance with one or both contrasts

To measure what each contrast contributes, we compared heads fitted on the T1w pass alone, on the FLAIR pass alone and on both passes (T1w+FLAIR, the default), with the same individuals, for the main downstream tasks of both cohorts (Supplementary Fig. 9). FLAIR alone (aligned to the template via T1w; Methods) scored about as well as T1w alone. The difference between the two was supported on two tasks in each cohort, with FLAIR higher for body mass index in KBASE and CERAD total score in Boramae and T1w higher for sex in KBASE and amyloid-PET positivity in Boramae (Supplementary Fig. 9a).

Adding FLAIR to T1w changed most scores little, by 0.045 or less on every main downstream task except body mass index in KBASE. The gain was supported for diagnosis (gain 0.024, 95% CI 0.007–0.043) and amyloid-PET positivity (0.017, 0.003–0.033) in KBASE, and for MMSE (0.036, 0.021–0.051), CERAD total score (0.033, 0.018–0.049), CDR-SB (0.016, 0.002–0.028) and age (0.028, 0.005–0.049) in Boramae, where diagnosis was slightly lower with both contrasts (−0.016, −0.027 to −0.004). The one large gain was for body mass index in KBASE (0.174, 0.108–0.239), the task that was predicted from regional image intensities and not from regional volumes. The gain depended on the individual’s own FLAIR image: when the FLAIR pass was replaced by that of another individual of the same split, the score fell below that of T1w alone on every main downstream task of both cohorts (Supplementary Fig. 9b).

The two grades of the Fazekas scale, which radiologists assign on FLAIR images, were predicted from T1w alone as well as from both contrasts (AUROC 0.908 versus 0.903 for the periventricular grade and 0.893 versus 0.899 for the deep grade, against 0.73 and 0.72 for age and sex alone; Supplementary Fig. 9d). Three comparators, BrainIAC and both BrainMVP backbones, had supported gains from FLAIR on both grades (for the periventricular grade, BrainIAC rose from 0.721 to 0.837 and BrainMVP U-Net from 0.767 to 0.870), and ASTRID with T1w alone remained above every comparator given both contrasts (difference from the best comparator 0.036, 95% CI 0.013–0.058, and 0.033, 0.010–0.057). Over the main downstream tasks, ASTRID with T1w alone scored higher than the best comparator given both contrasts on 11 of 13 in KBASE and on all 11 in Boramae. The difference was supported for CERAD total score, amyloid-PET positivity, age and sex in KBASE and for diagnosis, CDR-SB, amyloid-PET positivity, the two grades of the Fazekas scale and age in Boramae, and on no task in the other direction (Supplementary Fig. 9c).

## Discussion

A brain MRI foundation model organized around anatomy gave frozen embeddings that were more predictive than those of five comparators built on natural-image practice, in a research cohort and in a memory clinic that differ in recruitment and acquisition (Fig. 2), although several of the comparators were pretrained on more data. The advantage was not confined to one kind of question. It held for diagnosis, the scores of global cognition and severity, amyloid-PET positivity and age in both cohorts and for the grades of the Fazekas scale in the memory clinic, and on no main downstream task was the lead of a comparator supported.

Most older adults who undergo MRI for memory complaints are examined with a T1w and a FLAIR sequence, and the questions asked of these scans recur: whether cognitive impairment is present and how severe it is, whether amyloid pathology is likely, and how much small vessel disease there is. One cached embedding per scan addressed all three with linear heads. Its discrimination of amyloid-PET positivity from structural MRI alone (AUROC 0.89 in KBASE and 0.75 in Boramae) suggests that routinely acquired scans could help to decide who is referred for PET or fluid biomarker testing. The grades of the Fazekas scale were assigned by radiologists independently of the tool that produced ASTRID’s lesion targets, so their prediction is consistent with transfer of the lesion pretraining objective to an independent clinical label.

The anatomical design also allowed these predictions to be examined by brain structure, because every scan is described in the same anatomical coordinates. Diagnosis was concentrated in the hippocampus, the scores of global cognition and severity in the temporal cortex and the medial temporal lobe, and the grades of the Fazekas scale in the cerebral white matter. For tasks evaluated in both cohorts, these regional patterns agreed despite differences in scanners and recruitment. The heads had been fitted to clinical labels without regional constraints and the regions were located by the network’s own predicted segmentation, so the analysis did not impose these associations. Their agreement with established clinical neuroimaging of ageing and Alzheimer’s disease [1, 2] suggests that the embedding encodes disease-related information in anatomically meaningful terms. The same decomposition showed what regional volume does and does not explain. Volumes alone matched the full embedding for diagnosis in both cohorts, but not for amyloid-PET positivity in KBASE or the grades of the Fazekas scale in Boramae, and body mass index was predicted from regional image intensities and not from regional volumes. Such checks are straightforward when the embedding has anatomically defined parts, and we suggest that they accompany reports of foundation-model predictions.

Either contrast alone retained most of the two-contrast performance. The two grades of the Fazekas scale, which radiologists assign on FLAIR images, were predicted from T1w alone as well as from both contrasts, whereas three of the five comparators gained from the addition of FLAIR. This is consistent with pretraining in which each contrast must delineate the same regions and lesions and predict the other. Where a T1w image is acquired without FLAIR, ASTRID therefore loses little, and where both are available the second contrast adds a small gain that depends on the individual’s own image. With a head fitted on locally graded scans, an estimate from the T1w image might describe white matter hyperintensity burden where no usable FLAIR image exists.

The design is not specific to T1w and FLAIR. Further MRI sequences, such as diffusion, susceptibility-weighted or perfusion imaging, and other imaging modalities, such as PET, could be added as further views of the same anatomy under the same cross-contrast and segmentation objectives. Variables that structural MRI predicted poorly, including mood, sleep, glucose and lipid markers and two-year change in MMSE and CERAD total score (Supplementary Table 6), mark where such additions are most needed.

This study has limitations. Some concern how the evaluation was selected and how precise it is. The reported downstream tasks were selected after the evaluation scores had been inspected (Methods; Supplementary Table 6), and the comparisons should be confirmed with prespecified tasks in an independent cohort. ASTRID was evaluated with one training seed, and the evaluation set of KBASE (171 individuals) and the amyloid-PET subset of Boramae (134 individuals) were modest, so CIs were wide on several tasks. No analysis was corrected for multiple comparisons. All models, ASTRID included, were compared by linear probing, the standard test of what a pretrained representation encodes, with the comparators’ released weights. End-to-end fine-tuning was outside the scope of this study. NeuroVFM, which was pretrained on images with the skull, received skull-stripped images.

Others concern what the embedding and its regional analysis can show. Regional image intensities can carry signal that reflects acquisition or tissue properties rather than brain morphology, as for body mass index, and such a prediction should not be read as a brain finding. Because structures share most of their information, the regional analysis shows where a prediction is concentrated and does not identify a structure on which it depends. We did not pretrain single-contrast counterparts, and every FLAIR image was aligned to the template through the T1w image of the same visit, so the contribution of the cross-contrast objectives and the use of FLAIR without a T1w image remain untested.

The scope of the study is also limited. Both evaluation cohorts are Korean, prognosis is reported only as two-year change in CDR-SB in KBASE, and only T1w and FLAIR imaging were studied. The predictions do not replace amyloid PET, fluid biomarkers or a radiologist’s reading.

In summary, a brain MRI foundation model organized around anatomical regions predicted a range of clinical variables in older adults from one frozen embedding per scan, and its predictions could be related to brain structures. We suggest that brain MRI foundation models be designed around the properties of the images they read, evaluated externally in both research and clinical settings, and assessed for predictive accuracy and for whether their predictions can be related to anatomy.

## Methods

### Cohorts and splits

#### Internal dataset

The internal dataset comprised paired 3D T1w and 2D or 3D FLAIR images from three cohorts, each record being one T1w–FLAIR pair (Supplementary Table 1). Two were public research cohorts from North America, ADNI [7] (USA and Canada; images acquired 2009–2017) and HABS-HD [27] (Texas, USA; 2017–2024), and one was a private hospital cohort from YUHS (Republic of Korea; 2008–2025), obtained through the Yonsei Clinical Data Warehouse. In ADNI and HABS-HD, a pair consisted of the T1w and FLAIR series of one session. In YUHS, where acquisition dates are recorded only to the month, the T1w and FLAIR images of an individual were matched one-to-one by minimizing the total gap between their acquisition dates, and every pair fell within a single month. A pair was retained if both images were preprocessed without failure and both brain masks reached a Dice coefficient of at least 0.90. YUHS pairs further required a T1w image without contrast enhancement, fat suppression or special sequence and with slice thickness of at most 1.5 mm, a FLAIR image without contrast enhancement and no registration warning; individuals with conflicting identity records were excluded. In total, the internal dataset contained 18,279 pairs from 11,759 individuals: 3,232 pairs (704 individuals) from ADNI, 7,160 (4,765) from HABS-HD and 7,887 (6,290) from YUHS. Age, sex, diagnosis, scanner and protocol composition are summarized in Supplementary Table 1 and described in the Supplementary Methods, with acquisition parameters by scanner model in Supplementary Tables 7a and 7b.

#### Pretraining corpus

The pretraining corpus comprised the T1w–FLAIR pairs of the individuals assigned to the training split of the internal dataset (Splits, below). Each record contained the T1w and FLAIR files, an individual identifier, the split, age, diagnosis and the scan date. Of these, pretraining used only the images and, for the longitudinal objectives, the scan date; age and diagnosis were used for the splits and for model development.

#### Evaluation cohorts

Clinical tasks were evaluated in two cohorts that contributed no image to pretraining (Supplementary Table 2). KBASE [9] is a prospective Korean cohort of ageing and Alzheimer’s disease recruited at Seoul National University Hospital and the Seoul Metropolitan Government–Seoul National University (SMG-SNU) Boramae Medical Center, comprising cognitively normal older and younger adults and individuals with amnestic mild cognitive impairment or Alzheimer’s disease dementia, all with [^11^C]Pittsburgh compound B (PiB) PET. The Boramae cohort is a memory-clinic cohort of the SMG-SNU Boramae Medical Center; individuals whose baseline diagnosis was cognitively normal or subjective cognitive decline, amnestic mild cognitive impairment or dementia (Alzheimer’s disease, dementia with Lewy bodies, vascular dementia, frontotemporal dementia or mixed) were included. Its T1w and FLAIR images were exported from the hospital picture archiving system.

#### Splits

Individuals were assigned to splits with all visits of an individual in one split, stratified by diagnosis where available (in KBASE and Boramae, together with amyloid status) and balanced for demographic, clinical and acquisition variables, with limits on imbalance fixed in advance. In the pretraining cohorts, individuals were assigned to training (70%), validation (15%) and test (15%) splits; only images of training individuals were used for pretraining, and the design of the network was developed in these cohorts (Model development, below). In KBASE and Boramae, individuals were assigned to training (70%) and evaluation (30%) sets; linear heads were fitted on training individuals and scored on evaluation individuals, which were not used to fit or tune the heads, and only individuals with a usable T1w–FLAIR pair were analysed (Supplementary Table 2).

### Image preprocessing

All images were processed by one containerized pipeline, identical for every cohort, whose code, template, network weights and settings were fixed by hash for each run (Supplementary Fig. 1). Digital Imaging and Communications in Medicine (DICOM) series were read with SimpleITK [34, 35] through the Grassroots DICOM (GDCM) library after the orientation, spacing, dimensions and position of every slice had been checked, and patient metadata were discarded. No bias-field correction was applied. Brains were extracted in native space with HD-BET [36] (fast mode, without test-time augmentation), and the binary brain mask was saved with the skull-stripped image.

Each FLAIR image was aligned to the T1w image of the same visit by a rigid (six-parameter) transform. When either image had a submillimetre axis, the transform was fitted on a working grid in which such axes were resampled to about 1 mm and thick-slice axes were kept, and then refined at native resolution for up to ten iterations, a refinement that was kept only if it passed a guard against the working-grid fit; otherwise it was fitted on the native grid. The T1w image was aligned to the brain-extracted T1w image of the ICBM 2009c nonlinear symmetric MNI152 template (mni_icbm152_nlin_sym_09c; 1 mm, 193 × 229 × 193 voxels) [31, 32] by a rigid registration followed by an affine (12-parameter) registration and a full-resolution affine refinement; no nonlinear deformation was used, so that overall brain size and proportions are normalized to the template while local differences in shape, such as regional atrophy, are preserved. All registrations maximized Mattes mutual information [37] (50 histogram bins) within the brain, with random sampling of 5–20% of voxels, coarse-to-fine schedules (shrink factors 4, 2 and 1 with Gaussian smoothing of 2, 1 and 0 mm) and gradient-descent optimization with a fixed random seed. For the FLAIR-to-T1w registration, fits in both directions were compared. For both registrations, alternative initializations were tried when a fit failed or raised a geometry warning, and a guard rejected candidates with a reflection or implausible scaling and alternatives with lower brain overlap than the primary fit.

The FLAIR-to-T1w and T1w-to-MNI transforms were composed, so that each image was resampled only once into template space (linear interpolation for images, nearest neighbour for masks); this avoids independent registrations that would misalign the two contrasts of a visit. A fixed window of 160×192×160 voxels (template indices 18–177, 19–210 and 10–169 along the left–right, posterior–anterior and inferior–superior axes) was then cropped. The positive voxels of each cropped image were z-scored with their mean and standard deviation (population form, computed in double precision), the remaining voxels were set to zero, and the volume was reordered without interpolation to left–posterior–superior (LPS) orientation and stored at 1 mm. The network reads these volumes directly, without further normalization, cropping or reorientation. Quality-control measures recorded for every case, the output contract and software versions are described in the Supplementary Methods.

In the evaluation cohorts, the same pipeline was applied to the images as received: Boramae images with the skull, so that skull stripping was performed by HD-BET as for the pretraining corpus, and KBASE images after the distributor’s skull stripping, also performed with HD-BET, whose brain masks were used without repeating this step.

### Anatomical labels

Segmentation targets were derived from existing automated segmentations rather than produced for this study. FastSurfer [29] labels on the native T1w grid, remapped to 48 regions, were carried to the model grid with each scan’s own saved registration and nearest-neighbour sampling, giving 50 classes (background, 48 regions and an “other” class). A label was used only if its grid matched the scan’s native T1w grid and, after mapping, the labels explained at least half of the T1w intensity variance within the brain mask (*η*^2^ ≥ 0.5) and covered at least 60% of the mask; no template or other scan was substituted for a failed label. Labels were stored at 2 mm as the most frequent class in each 2^3^ block and were available for ADNI training and validation visits (2,252 pairs of the training split).

### Network architecture

#### Overview

ASTRID is a 3D convolutional encoder–decoder with skip connections in the style of U-Net [28, 38], with a small transformer [39] placed only at its coarsest level, an arrangement used previously in medical image segmentation [40] (Fig. 1a and Supplementary Fig. 2). A stem reads the 1 mm input with one convolution and passes it to 2 mm with a strided convolution. Convolutional stages then process local anatomy at 2, 4 and 8 mm, where the number of positions is large. Self-attention, whose cost grows with the square of the number of positions, operates only on the 1,200 cells of the 16 mm grid, obtained by averaging the 8 mm map over 2 × 2 × 2 positions. There it adds whole-brain context such as relations between hemispheres and distant regions, and its output is copied back to the 8 mm positions and added to the 8 mm map. At 4 mm the same operation would involve 76,800 positions and about 4,000 times the cost. The decoder returns to 4 and 2 mm, and all output heads read the 2 mm decoder map. The network reads one volume at a time and processes T1w and FLAIR images with the same weights. Layer-by-layer details of the stem, encoder, transformer, decoder and output heads are given in Supplementary Fig. 2 and the Supplementary Methods.

#### Configuration

The stem has 8 channels, and the 2, 4 and 8 mm stages have 32, 160 and 320 channels with 2, 3 and 4 residual blocks. A learned modality vector *e_m_*, one for each contrast *m*, is added to the 2 mm map after the stem. The transformer has six layers of width 320 with eight heads and a feed-forward width of 1,280, and its cells carry a learned positional embedding. The decoder maps have 160 channels at 4 mm and 32 at 2 mm. ASTRID has 39 million parameters (38,876,492 during pretraining). The convolutional stages hold 26.39 million of them, the transformer 7.78 million including 0.38 million for the positional embedding, the downsampling convolutions 1.52 million, the decoder 2.93 million and the stem, modality vectors and output heads 0.01 million; the training-only longitudinal modules (Supplementary Fig. 3) account for 0.24 million. The lesion output (33 parameters) was removed after pretraining, leaving 38,876,459 parameters in the model used for all downstream tasks; the longitudinal modules remain in its weights but are not used when embeddings are computed.

### Pretraining objectives

#### Passes and hiding

Each forward batch contained 4 visits, and gradients were accumulated over four batches, giving 16 visits per update. Each visit was passed through the network twice, once as T1w and once as FLAIR, so that one update covered 32 passes. Half of the visits in each batch were anchors and the other half their partners for the longitudinal objectives (below). In each anchor pass, with probability 0.5, 60% of the 16 mm blocks (720 of 1,200) were hidden from the encoder (masked), so that about a quarter of all passes had hidden blocks; partner passes were never hidden, so that they always served as clean prediction targets. Hidden voxels were set to zero, and a second input channel marked where the volume was hidden. The hidden pattern was drawn independently for each pass and each epoch from a seed determined by the training seed, the epoch, the contrast and the visit, so that it is exactly reproducible.

#### Targets

Image targets were defined at 1 mm, and anatomical labels and lesion maps at 2 mm. Each position of the 2 mm decoder map predicted the eight 1 mm voxels it covers. Image errors were weighted by *w* = 0.1 + 0.9 **1**[brain], where the indicator **1**[*·*] is 1 if its condition holds and 0 otherwise, and the brain is the 1 mm brain mask of the input image. Let *ŷ*^own^ and *ŷ*^oth^ be the predicted input and other contrast, *y*^own^ and *y*^oth^ their targets and *h* the hidden map at 1 mm. The image and segmentation terms were

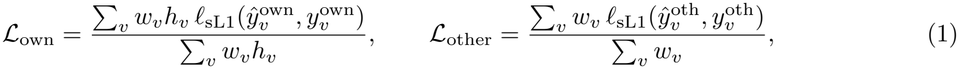

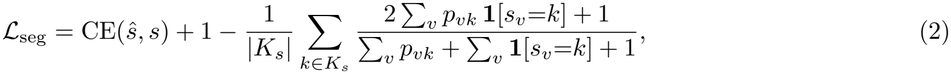

where *v* indexes 1 mm voxels in equation (1) and 2 mm voxels in equation (2), *ℓ*_sL1_ is the smooth L1 loss (quadratic below an absolute error of 1 and linear above), *s* is the label map, *ŝ* the predicted class logits, *p_vk_* the predicted probability of class *k* at voxel *v* (softmax of *ŝ*), CE the cross-entropy averaged over voxels and *K_s_* the set of classes present in *s* (cross-entropy plus soft Dice [41]). The sums in equation (1) run over the voxels of all passes of a forward batch, and a term whose denominator is zero is set to zero. Over a batch, the Dice term of equation (2) is averaged over all pairs of a label map and a class present in it.

A fourth output, one channel at 2 mm, predicted white matter lesions. Lesion maps were derived from LST-AI [30] segmentations of white matter hyperintensities, which were produced automatically and not reviewed, and were available for ADNI and HABS-HD visits but not for YUHS. Each binary mask was carried from the FLAIR grid to the model grid with the scan’s saved registration and linear interpolation, giving the lesion fraction of each 1 mm voxel, and averaged to the fraction *q_v_* of each 2 mm voxel. A map was used only if the cohort, the image identifiers and the checksums of both images matched the visit record; 7,248 pairs of the training split had a map, and no map was made for test visits. With *q̂_v_* the predicted lesion logit and *σ* the logistic function, the lesion term was

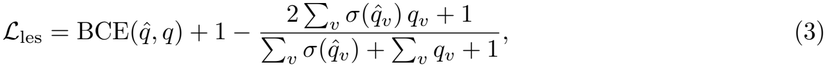

where BCE is the binary cross-entropy with the fraction *q_v_* as a soft target, averaged over voxels, and the average and the sums run over all 2 mm voxels of the passes in a batch that had a map.

*L*_own_ is non-zero only for passes with hidden blocks, *L*_other_ applies to every pass, *L*_seg_ applies only to labelled visits and *L*_les_ to both passes of visits with a lesion map. The objective was *L* = *L*_own_ + *L*_other_ + *L*_seg_ + 0.2 *L*_les_, to which the longitudinal terms below were added. The T1w and FLAIR passes of a visit share one label map and one lesion map. The lesion output was used only during pretraining.

#### Bias-field augmentation

Images were not corrected for intensity non-uniformity (Image preprocessing), so each volume keeps a slowly varying bias field that depends on the scanner, the receive coil and the protocol [42] and therefore differs between sites. To reduce the dependence of the learned features on this non-uniformity, a smooth multiplicative intensity field was applied to the input of every pass during pretraining. A grid of 4 × 5 × 4 independent standard normal values was interpolated trilinearly to the image grid and standardized over the non-zero voxels of the volume, giving a field *g*. The non-zero voxels were shifted so that their minimum was zero and multiplied by exp(*a g*), where the strength *a* was drawn uniformly between 0 and 0.12 with probability 0.8 and was zero otherwise, and the volume was z-scored again over the same voxels. The field was drawn independently for every pass and applied before blocks were hidden. It changed only the input of the encoder: the image, segmentation and lesion targets were those of the volume without the augmentation. The augmentation was not applied at validation or when embeddings were computed. Its effect was checked in 200 healthy training and validation individuals of ADNI and HABS-HD (100 each): when the bias field of an image was removed with N4 correction [42], the global vector and region tokens moved 0.49–0.61 times as far in networks trained with this augmentation as in networks of the same architecture trained without it (10 epochs, three seeds; Supplementary Table 8). The augmentation affects only what the network computes: the regional intensities and the white matter table of the embedding are measured on the input image itself and retain its bias field. Apart from this augmentation and the altered copies used by the longitudinal objectives (below), the input was not augmented: volumes were never flipped, cropped, rotated or rescaled, so that every grid position kept its template location.

#### Optimization

ASTRID was trained for 20 epochs with AdamW [43] (peak learning rate 10^−3^, *β* = (0.9, 0.999), weight decay 0.05 on all parameters except biases, normalization parameters and the positional embedding of the transformer), a linear warm-up over the first 0.2 epochs followed by cosine decay to zero, gradient clipping at a norm of 1.0 and bfloat16 mixed precision, on one NVIDIA H100 80GB GPU (about 29 minutes per epoch). In each epoch, one image pair was drawn for every imaging session of the training individuals (a session with several records, such as repeat acquisitions, contributed one of them) and the sessions were shuffled; every second session served as an anchor and was loaded with its partner, so that an epoch comprised 3,089 forward batches (773 updates) and training 15,460 updates. The weights after the last epoch were used, without selecting a checkpoint on validation data or averaging weights.

#### Longitudinal objectives

Two training-only objectives (Supplementary Fig. 3) relate visits of the same individual. Each pass is summarized as a token table of 48 regional vectors and one global vector, computed with learned projections; the token table is used only in training and is distinct from the region tokens of the embedding, which use a fixed projection (Embedding, below). A predictor receives the token table of one pass and the time gap to a partner pass and predicts the partner’s token table, and an interval head estimates the gap from the difference between two token tables. Partners were another visit of the same individual in the same contrast or the other contrast of the same visit (gap zero); an individual with a single visit was paired with an augmented copy of that visit (gap zero). Only scan dates were used. The gradient of these terms at the 2 mm decoder map was limited to half that of the *L*_own_, *L*_other_ and *L*_seg_ terms. Details are given in the Supplementary Methods.

#### Model development

The effect of each design component was examined in the pretraining cohorts, by pooled cross-validation over training and validation individuals of ADNI and HABS-HD on brain age, diagnosis, white matter hyperintensity volume and morphometric endpoints, and by the pretraining objectives on validation individuals (Supplementary Table 8).

### Embedding

All embeddings were computed once from complete volumes with no hidden blocks (*h* = 0) with the network frozen, and cached. Let *p_vk_* be the predicted probability of region *k* at 2 mm voxel *v* (softmax over the 50 classes). The ASTRID embedding of one pass comprised five blocks (Fig. 1b and Supplementary Fig. 2d):

*Region tokens:* the 32 channels of the 2 mm decoder map *d*_2_, with value *d*_2,*v*_ *∈* R^32^ at voxel *v*, were reduced to 16 by a fixed random projection *P ∈* R^32×16^ (independent Gaussian entries of variance 1/32, drawn once with a fixed seed and never trained), and for each of the 48 regions *k* and each of the 16 channels *c*, *μ_kc_* = *∑_v_p_vk_* (*P^⊤^d_2,v_*)*_c_*/∑_*v*_*p*_*vk*_ (48 × 16 values). These carry the learned features of the network, organized by the model’s own segmentation.

*Region volumes: V_k_* = 0.008∑*_v_p_vk_* mL for the 48 regions and the “other” class (49 values).

*Regional intensity:* the mean and standard deviation of the input, averaged to 2 mm, over the voxels inside the brain mask, weighted by *p_vk_*, for each of the 48 regions (96 values).

*White matter table:* cerebral white matter, the predicted probability summed over the cerebral white matter classes of both hemispheres within the brain mask, was divided into a fixed grid of 8 × 8 × 8 blocks of 20 × 24 × 20 mm. In each cohort, blocks containing on average at least 0.5 mL of white matter in the T1w passes of the individuals used to fit the linear heads were retained (177 blocks in KBASE and 181 in Boramae), and for each retained block the white matter volume and the mean and standard deviation of the image within it, weighted by the white matter probability, were recorded (three values per block). *Global vector* : the means over the brain of the 8 mm map after the transformer, *u*_8_ (320 channels), and of the 4 mm encoder map *s*_4_ (160 channels), each weighted by the brain mask averaged to its grid (480 values).

One pass thus gave 1,924 values in KBASE and 1,936 in Boramae. T1w-only embeddings used the T1w pass; T1w+FLAIR embeddings, used throughout unless stated otherwise, concatenated the two passes (3,848 values in KBASE and 3,872 in Boramae). All quantities except the white matter block selection were computed per scan without reference to other scans.

### Downstream tasks and linear heads

The downstream tasks considered for this article, 57 in KBASE and 29 in Boramae, were defined before scoring and each assigned to one domain (Supplementary Table 6). Amyloid-PET positivity was defined in KBASE from [^11^C]PiB PET as a global cortical standardized uptake value ratio (SUVR) above 1.4, and in Boramae by visual read (equivocal scans excluded). Diagnosis was scored in KBASE as cognitively normal older adults, amnestic mild cognitive impairment or Alzheimer’s disease dementia (younger normal adults and other diagnoses excluded) and in Boramae as cognitively normal or subjective cognitive decline, amnestic mild cognitive impairment or dementia of any cause. Dementia aetiology in Boramae contrasted Alzheimer’s disease with other causes among individuals with dementia. In Boramae, white matter hyperintensities were taken from radiology reports as the periventricular and deep grades of the Fazekas scale and scored as binary tasks, grade 2 or 3 versus grade 1 (no individual had grade 0). Timed tests were log-transformed. Two-year change tasks used the earliest eligible visit of each individual. Three-level diagnosis was scored by macro-averaged one-versus-rest AUROC.

#### Linear heads

For each downstream task, a linear head was fitted on frozen features: ridge regression [44] for regression tasks and logistic regression for binary tasks and three-level diagnosis, implemented in scikit-learn [45]. Features were standardized with individual-weighted statistics of the training individuals and clipped at *±*5, and every individual had a total weight of one. Regularization strength was chosen by cross-validation within the training individuals. The same protocol was applied to every model.

#### Reported tasks

The downstream tasks reported in this article were selected from these tasks by four rules applied in the same way to both cohorts. (i) A regression task was reported only if ASTRID reached R^2^ *>* 0.2 on the evaluation individuals; category fluency in Boramae (R^2^ 0.183) was reported in the Supplementary Results as an exception because of its clinical relevance. Binary tasks and diagnosis were not subject to this rule. (ii) The Clinical Dementia Rating was represented by CDR-SB; the global score and the box scores, which are derived from the same assessment, were not analysed separately. (iii) In KBASE, tasks on white matter lesion measures from LST-AI [30] segmentations were not reported, because LST-AI also produced the lesion maps that ASTRID was trained to delineate. (iv) Tasks were reported in the main text if they concerned global cognition and severity, amyloid PET, white matter hyperintensities, demographics, vascular and metabolic risk or prognosis, and in the Supplementary Results if their targets were domain-specific cognitive tests or, in Boramae, measures of daily function. This gave 13 main downstream tasks in KBASE and 11 in Boramae, and 14 and 8 supplementary downstream tasks. The tasks considered are listed with the reason for inclusion or exclusion in Supplementary Table 6.

### Comparison with released foundation models

ASTRID was compared with four brain MRI foundation models that have peer-reviewed publications and publicly released weights, each used with its authors’ released weights and preprocessing (design differences are summarized in Supplementary Table 9): NeuroVFM [19], BrainIAC [10], BrainMVP [17] and BrainAnytime [18]. BrainMVP was released with U-Net and UniFormer backbones, and both were evaluated, giving five comparators. The scan-level features of each model were taken as its authors’ code or model card specifies: the first token of the encoder for BrainIAC and the class token for BrainAnytime. For NeuroVFM and BrainMVP, whose released code defines no single feature vector, the encoder output was averaged (for BrainMVP, that of the last encoder stage). For T1w+FLAIR, BrainAnytime received both images together, and for the other models the features of the two images were concatenated. NeuroVFM, which was pretrained on images with the skull, was given skull-stripped images in both cohorts. All models were evaluated with the same heads, individuals and scoring.

For each task, ASTRID was counted as ranking first if it scored higher than all five comparators. Its difference from each of the five comparators was estimated on paired bootstrap resamples (Statistical analysis); statements that the lead of no comparator was supported refer to all five. Figures and tables report the difference from the best comparator, the highest-scoring of the five for that task. For regression tasks, the MAE between predicted and observed values was computed from the same predictions as a secondary measure and compared in the same way with the comparator that had the lowest error, which need not be the one with the highest R^2^.

### Label efficiency

For each task, linear heads were refitted on subsets of the training individuals with a label for that task: one or five individuals per class for binary tasks and diagnosis, five individuals for regression tasks, and 10, 20, 40, 60, 80 and 100% of the training individuals (the share of labels), with all visits of the selected individuals. Subsets were nested, each containing the smaller subsets of the same draw, and for binary tasks and diagnosis the percentage subsets kept the class proportions; each subset size below 100% was drawn 20 times, and the same draws were used for every model. Regularization strength was chosen by cross-validation within the selected individuals, or set to a value fixed in advance where a subset was too small for cross-validation. Scores on the evaluation individuals were averaged over the draws, and fits that did not converge were excluded from the mean. This analysis is reported for the main downstream tasks of both cohorts. For each task we report the smallest share of labels with which ASTRID’s mean score was at or above that of the best comparator trained with all labels, and the difference between ASTRID and the best comparator at the same share of labels. On a task near chance the mean score need not increase with the share of labels, so this share can be reached although the full-label score is lower, as for hyperlipidaemia in KBASE.

### Regional contribution analysis

Twenty-seven groups of features were defined in the ASTRID embedding: 23 anatomical structures, formed by merging left and right regions and assigning to each structure its region tokens, region volumes and regional intensities from both passes (frontal, temporal, parietal and occipital cortex, insula, cingulate cortex, hippocampus, amygdala, thalamus, caudate, putamen, pallidum, accumbens, ventral diencephalon, cerebral white matter, lateral ventricle, inferior lateral ventricle, third and fourth ventricles, external CSF, cerebellar cortex and white matter, brainstem), three bands of white matter blocks (the anterior three, middle two and posterior three of the eight rows of the block grid along the anterior–posterior axis), and the global vector. A structure contained 76 features, or 38 if it had a single label (third and fourth ventricles, external CSF, brainstem and ventral diencephalon); the white matter bands contained 312–414 features and the global vector 960. The 23 structures comprised 41 of the 48 regions; the features of the remaining seven regions and the volume of the “other” class (268 features) were not assigned to a group. For every main and supplementary downstream task of both cohorts, the linear head was refitted under the protocol above on the features of one group alone (*single-structure* score) and on all features except those of that group (*removal*). The difference between a single-structure score and the mean of the 23 single-structure scores, and the loss on removal against the full embedding, were computed on the same 2,000 bootstrap resamples of individuals; a structure was said to stand out when the 95% CI of the first difference lay above zero, and a removal to lower the score when the 95% CI of the change lay below zero. Because the white matter bands and the global vector contain several times as many features as a structure, they were not compared with the structures; the bands are shown separately (Supplementary Fig. 5). Agreement between the cohorts was measured for the seven main downstream tasks shared by them, as the Spearman correlation across the 23 structures between the single-structure scores in KBASE and in Boramae; it was compared with the correlations between different tasks, and the mean correlation of the correct pairing was located among those of all 5,040 pairings of the seven tasks between the cohorts. Single-structure scores were also expressed as a percentage of the full score above chance (R^2^ 0, AUROC 0.5). Heads were also fitted on the regional volumes, the region tokens or the regional intensities of the 23 structures alone (82, 1,312 and 164 features), and on age and sex alone without the image. For display, the predicted segmentations of each cohort were combined into a modal map by taking the most frequent region at each position. The analysis was not corrected for multiple comparisons.

### Attribution maps

For each model, linear heads for MMSE, amyloid-PET positivity and body mass index were fitted on the T1w+FLAIR features of KBASE training individuals as above. Attributions were computed with expected gradients, using four reference scans per individual drawn from 128 cognitively normal training individuals, and the maps of the two images were added. Each comparator was explained on its own preprocessed input, with its internal resizing and normalization included, and its map was moved to the ASTRID input grid by affine registration of that input to the visit’s ASTRID input [34, 37], keeping the sum of the map. Maps were averaged over 20 individuals per group, one visit each, drawn from training and evaluation individuals: individuals aged 55 or older in the lowest quarter of MMSE, amyloid-PET-positive individuals, and individuals aged 55 or older in the highest quarter of body mass index. For display, the maps were smoothed with a 2 mm Gaussian kernel and expressed per 16 mm cube.

### Analysis of the two contrasts

The T1w+FLAIR embedding of ASTRID is the concatenation of its T1w and FLAIR passes. The FLAIR pass is not independent of the T1w image, through which every FLAIR image was aligned to the template (Image preprocessing). For every main downstream task of both cohorts, heads were fitted on the T1w pass alone, on the FLAIR pass alone and on both, under the same protocol and with the same individuals, and differences between inputs were given with 95% CIs from 2,000 bootstrap resamples of evaluation individuals, the same resamples for every input and model. As a control for the number of features, the FLAIR pass of each individual was replaced by that of another individual of the same split, five times; the head was refitted each time and the five scores were averaged. Each comparator was scored with T1w alone and with both contrasts under the same protocol, and ASTRID with T1w alone was compared with the best comparator given both contrasts (the comparator with the highest two-contrast score for that task).

### Embedding map

The ASTRID embeddings of 1,147 KBASE visits from 569 individuals were standardized and summarized by their first two principal components. To separate disease from ageing, the linear contribution of age, age squared and sex was then removed from every feature of the standardized embedding by least squares (23% of its variance), and the principal components of the remainder were computed. Apart from age and sex, no label entered either computation; age and CDR-SB were used afterwards only to set the sign of the first component, which increases with age (embedding) or with CDR-SB (after removal). Axes are expressed in standard deviations of that component. Maps show the middle 99% of the visits on each axis (10 and 15 visits lie outside before and after removal). Group labels are drawn with one point per visit. For continuous labels, visits were grouped into hexagonal cells and each cell was coloured by the mean label of its visits; cells with fewer than five visits or fewer than three individuals are not shown. Along the first axis after removal, the distribution of the visits of each diagnostic and amyloid group was estimated with a Gaussian kernel (Scott’s bandwidth), and the means of CDR-SB, MMSE and CERAD total score were computed in tenths of the visits, with 95% CIs from 2,000 bootstrap resamples of individuals.

### Statistical analysis

Uncertainty was estimated with 2,000 bootstrap resamples of individuals [46]. For each task, the difference between ASTRID and each comparator was computed on the same resamples (paired) and reported with its 95% percentile CI. A difference is called supported when this CI excluded zero; no adjustment was made for multiple comparisons. CIs reflect the sampling of individuals and not variation across training seeds. Analyses used Python 3.11, PyTorch [47] 2.13, MONAI 1.6, NumPy 2.4, scikit-learn 1.9 and nibabel 5.4.

## Data availability

ADNI data are available to qualified researchers on application through the ADNI website (https://adni.loni.usc.edu). HABS-HD data are available from the University of North Texas Health Science Center Institute for Translational Research upon application. KBASE data are not publicly available but may be made available upon reasonable request and approval by the relevant institutional review board and the KBASE data-sharing committee; requests may be directed to the KBASE Research Group’s administrative coordinator. Data from Yonsei University Health System and the SMG-SNU Boramae Medical Center are not publicly available owing to patient privacy regulations.

## Code availability

All code used in this study, together with the pretrained ASTRID weights and documentation for applying the model to new data, will be made publicly available in a GitHub repository upon publication.

## Acknowledgements

We thank the participants of the ADNI, HABS-HD and KBASE studies. We also thank Byoung Seok Ye, Jinhak Kim, Chang-Bae Bang, Gyutaek Oh and Byung-Hoon Kim (Yonsei University College of Medicine) and Young Ah Kim and Hyun Sook Seong (Division of Digital Health, Yonsei University) for providing the Yonsei Clinical Data Warehouse data. Data collection and sharing for the Alzheimer’s Disease Neuroimaging Initiative (ADNI) is funded by the National Institute on Aging (National Institutes of Health Grant U19 AG024904). The grantee organization is the Northern California Institute for Research and Education. In the past, ADNI has also received funding from the National Institute of Biomedical Imaging and Bioengineering, the Canadian Institutes of Health Research, and private sector contributions through the Foundation for the National Institutes of Health (FNIH) including generous contributions from the following: AbbVie, Alzheimer’s Association; Alzheimer’s Drug Discovery Foundation; Araclon Biotech; BioClinica, Inc.; Biogen; Bristol-Myers Squibb Company; CereSpir, Inc.; Cogstate; Eisai Inc.; Elan Pharmaceuticals, Inc.; Eli Lilly and Company; EuroImmun; F. Hoffmann-La Roche Ltd and its affiliated company Genentech, Inc.; Fujirebio; GE Healthcare; IXICO Ltd.; Janssen Alzheimer Immunotherapy Research & Development, LLC.; Johnson & Johnson Pharmaceutical Research & Development LLC.; Lumosity; Lundbeck; Merck & Co., Inc.; Meso Scale Diagnostics, LLC.; NeuroRx Research; Neurotrack Technologies; Novartis Pharmaceuticals Corporation; Pfizer Inc.; Piramal Imaging; Servier; Takeda Pharmaceutical Company; and Transition Therapeutics. The HABS-HD research reported in this publication was supported by the National Institute on Aging of the National Institutes of Health under Award Numbers R01AG054073, R01AG058533, R01AG070862, P41EB015922, and U19AG078109. The content is solely the responsibility of the authors and does not necessarily represent the official views of the National Institutes of Health.

## Author contributions

Z.R. and B.C. contributed equally. Z.R., B.C. and J.-Y.L. conceived the study. Z.R., B.C., K.L., J.S. and G.R. designed the model and the evaluation, developed the software and the preprocessing pipeline, curated the data and performed the analyses. Y.W. and S.M. curated the clinical data of the downstream tasks, performed the clinical analyses and interpreted their clinical relevance. K.L., J.S. and G.R. built the computing infrastructure. E.K. provided the Yonsei University Health System imaging data and advised on their clinical characteristics. M.S.B. provided the KBASE data and advised on the KBASE clinical, cognitive and amyloid-PET measures. Z.R., B.C., K.L., J.S. and G.R. prepared the figures and wrote the manuscript, and all authors reviewed and edited it. J.-Y.L. supervised the study and acquired funding.

## Ethics approval and consent to participate

The study protocol was approved by the Institutional Review Boards of Seoul National University Hospital (IRB No. C-1401-027-547 & IRB No. 1610-140-805), SMG-SNU Boramae Medical Center (IRB No. 26-2015-60 and IRB No. 40-2026-23), and Severance Hospital, Yonsei University Health System (IRB No. 4-2026-0344). ADNI and HABS-HD data were used under their data use agreements. All methods were carried out in accordance with relevant guidelines and regulations.

## Additional information

**Supplementary information** The online version contains Supplementary Figs 1–10, Supplementary Tables 1–9, Supplementary Methods and Supplementary Results.

## Supplementary Information

**Supplementary Fig. 1.**
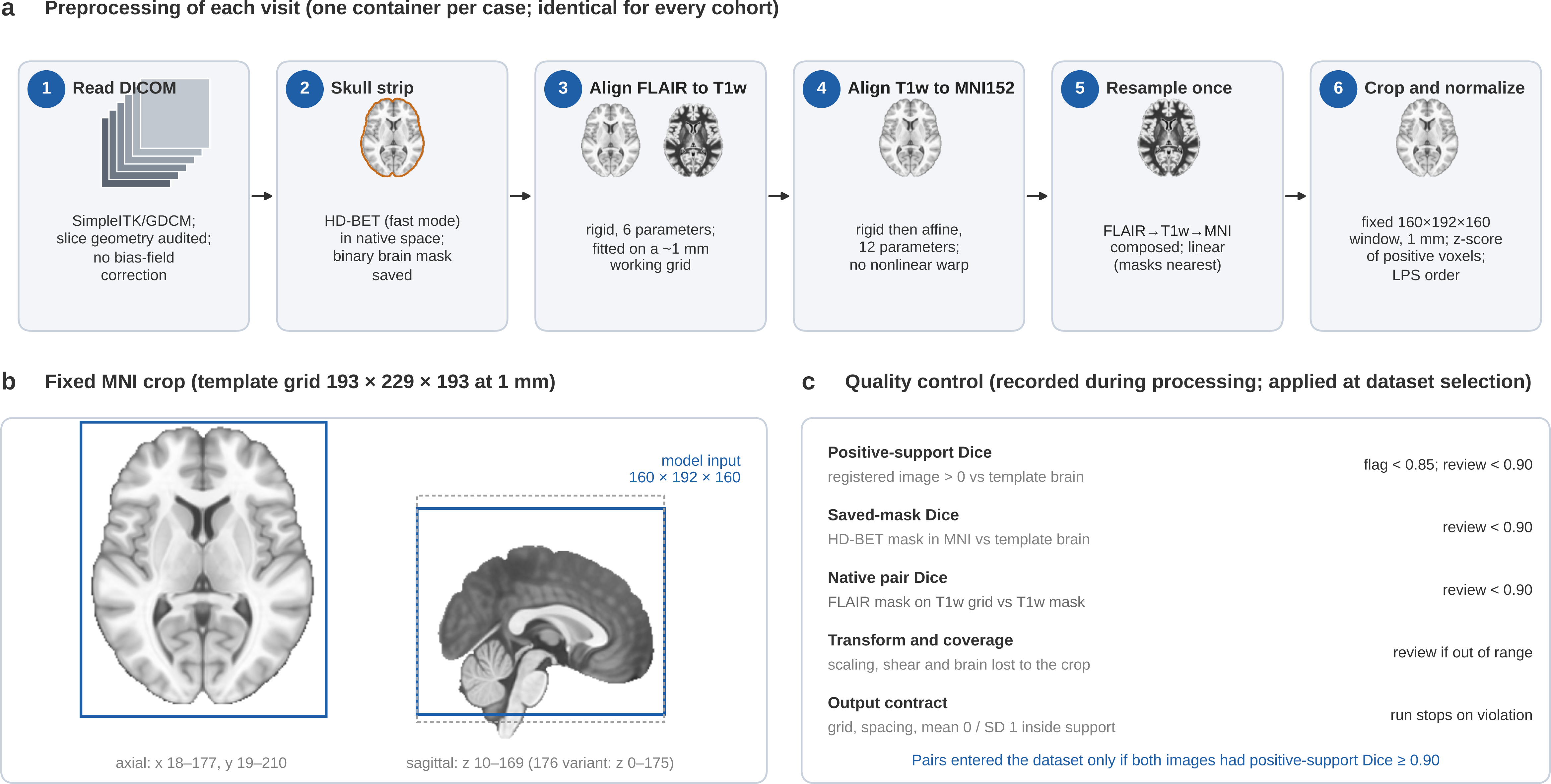
Image preprocessing. **a**, Each visit is processed by the same containerized pipeline: DICOM import with slice-geometry checks, HD-BET skull stripping in native space, rigid alignment of FLAIR to the T1-weighted (T1w) image of the visit, rigid-then-affine alignment of the T1w image to the MNI152 template, a single resampling of each image through the composed transforms, and a fixed crop followed by z-scoring of positive voxels and reordering to LPS. No bias-field correction or nonlinear deformation is applied. **b**, The fixed crop on the 1 mm template grid (blue, model input of 160 × 192 × 160 voxels; dashed, the 176-slice variant that was not used). **c**, Quality-control measures recorded for every case. Brain images are illustrations based on the ICBM 2009c nonlinear symmetric template.

**Supplementary Fig. 2.**
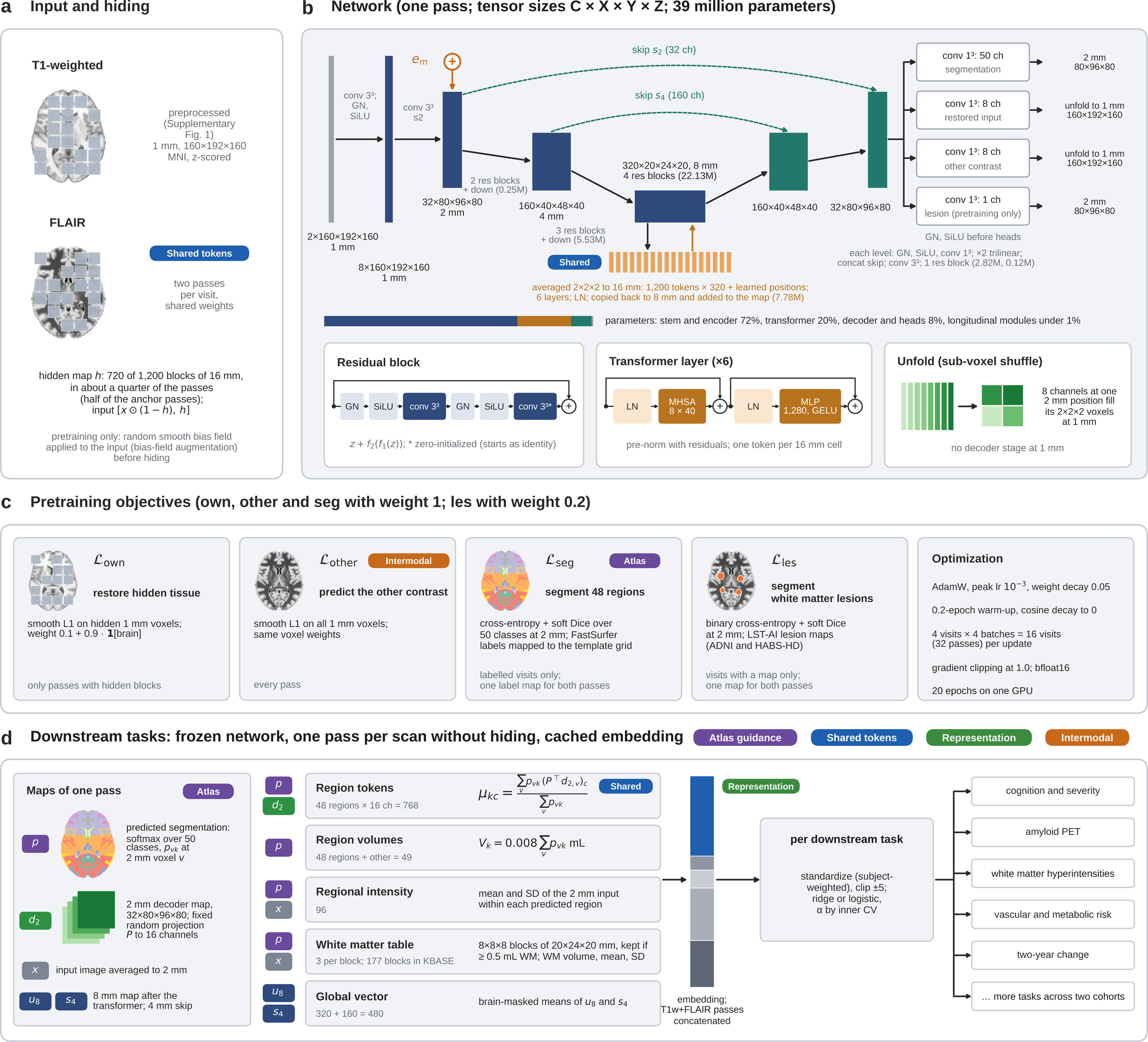
Detailed architecture of ASTRID. **a**, The preprocessed T1w and FLAIR scans of a visit (Supplementary Fig. 1) pass separately through one network; in about a quarter of the passes (half of the anchor passes), 60% of the 16 mm blocks (720 of 1,200) are hidden, and the hidden map is supplied as a second input channel; during pretraining, a random smooth bias field is applied to the input before blocks are hidden (Methods). **b**, Network for one pass, with tensor sizes (channels × grid) and parameter counts (39 million in total: stem and encoder 72%, transformer 20%, decoder and output heads 8%, training-only longitudinal modules under 1%); feature maps are drawn taller for larger grids and wider for more channels (not to scale). Insets show a residual block (second convolution zero-initialized, so that each block starts as the identity), a pre-norm transformer layer and the unfold operation, which maps the eight channels of a 2 mm position to its 2 × 2 × 2 voxels at 1 mm (Supplementary Methods, equation (S1)). **c**, Pretraining objectives and optimization settings; the two training-only longitudinal objectives added to them are shown in Supplementary Fig. 3. **d**, Embedding used for the downstream tasks: its blocks and their sizes; the coloured letters mark the maps of the frozen pass from which each block is computed. Tags mark where the four design principles named in ASTRID are implemented (Fig. 1c). Brain images are illustrations based on the ICBM 2009c nonlinear symmetric template.

**Supplementary Fig. 3.**
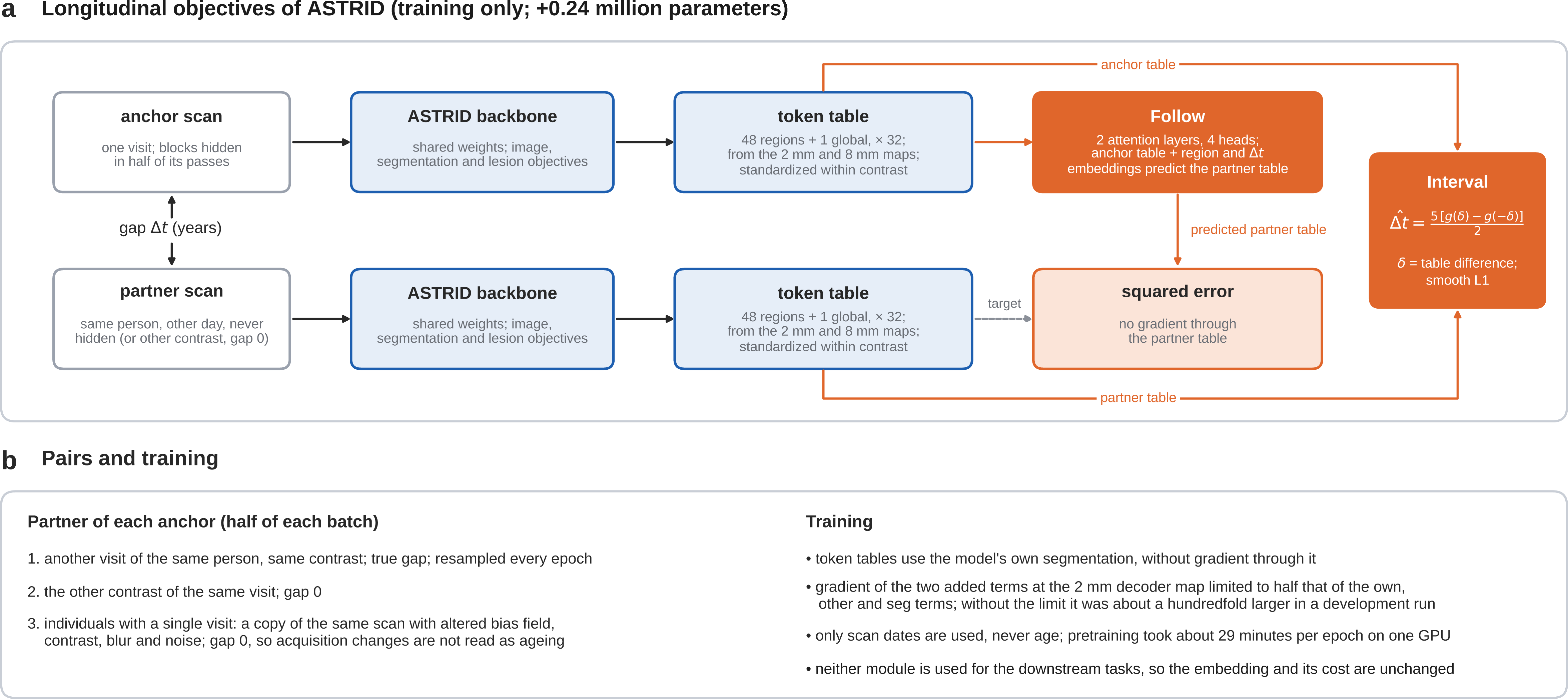
Training-only longitudinal objectives of ASTRID. **a**, Two training-only objectives (0.24 million parameters) are added to the image, segmentation and lesion objectives. Each pass is summarized as a token table of 48 regional vectors and one global vector; a predictor (Follow) receives the anchor table and the time gap and predicts the partner table, and an interval head estimates the gap from the difference between the two token tables, antisymmetric in the order of the pair. **b**, How partners are chosen and how the added objectives are balanced during training (Supplementary Methods, Longitudinal objectives).

**Supplementary Fig. 4.**
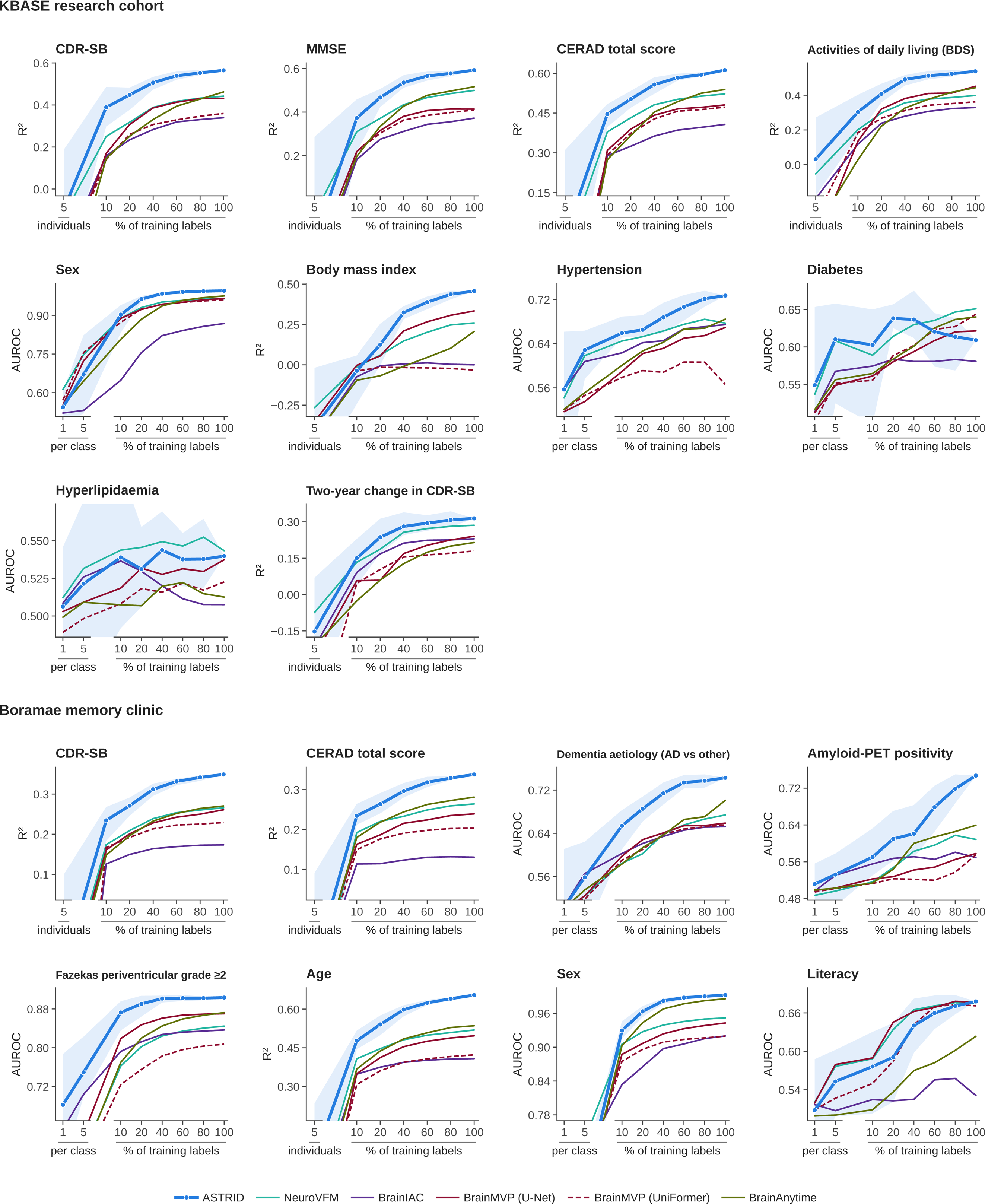
Label efficiency for the remaining downstream tasks of Fig. 2. Score against the labels used to fit the linear head, drawn as in Fig. 3a–f, for the tasks of Fig. 2 that are not panels of Fig. 3: one or five individuals per class (AUROC) or five individuals (R^2^), then 10–100% of the training individuals. Lines, mean of 20 draws; band, 10th–90th percentile of the draws for ASTRID; scores below the axis range are not shown. AD, Alzheimer’s disease; BDS, Blessed Dementia Scale; CDR-SB, Clinical Dementia Rating sum of boxes.

**Supplementary Fig. 5.**
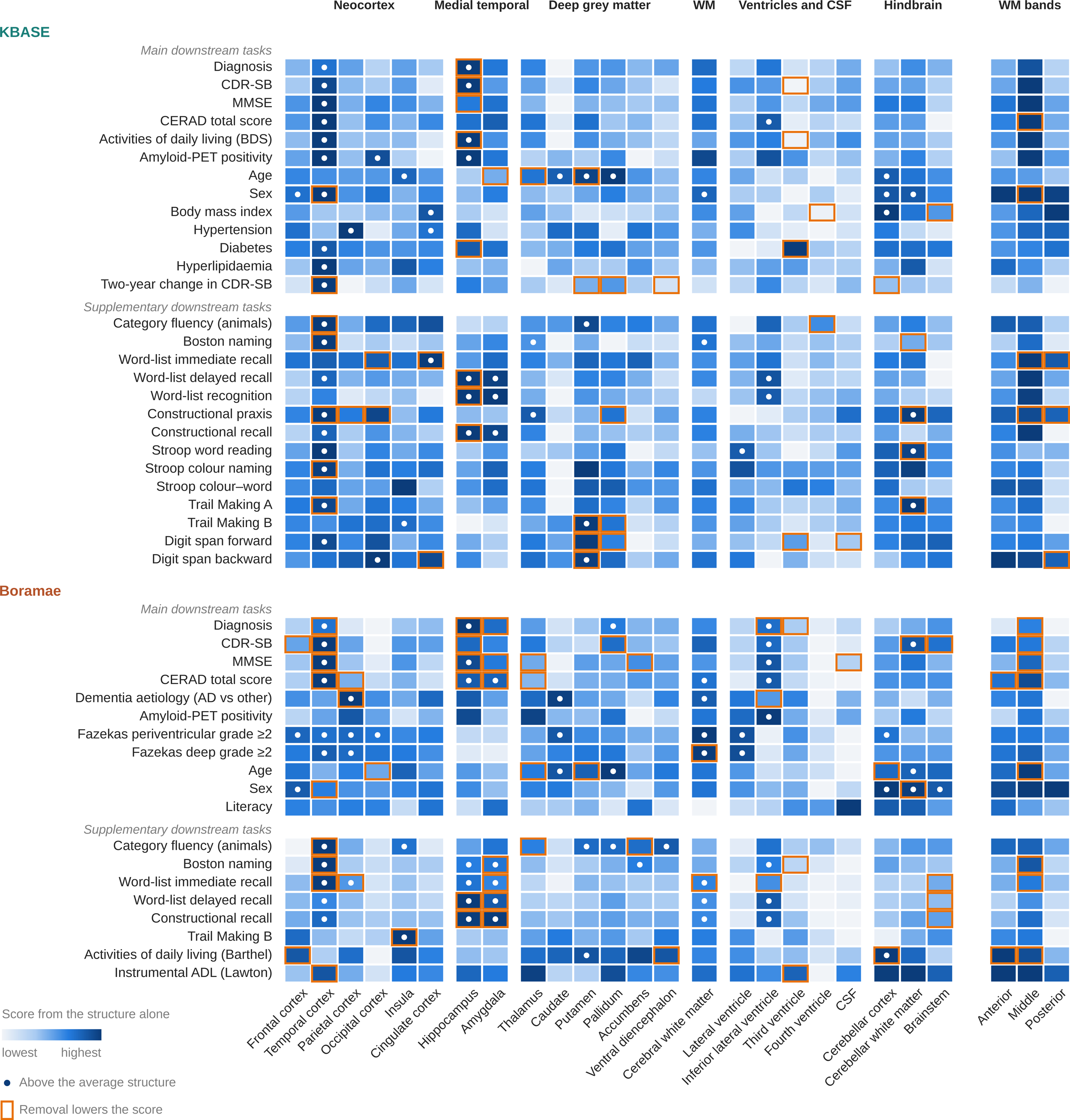
Single-structure scores for every downstream task. As Fig. 4d, for the main and supplementary downstream tasks of both cohorts: shading, score of the linear head refitted on one structure alone, from the lowest to the highest of the 23 structures for that task; dots, above the average structure. Orange outline, removing the structure lowered the score (95% bootstrap CI excludes zero). WM bands, three anterior–posterior bands of white matter blocks, shaded on the scale of the structures; they contain four to five times as many features as a structure and are not compared with the structures. ADL, activities of daily living; AD, Alzheimer’s disease; BDS, Blessed Dementia Scale; CDR-SB, Clinical Dementia Rating sum of boxes; WM, cerebral white matter.

**Supplementary Fig. 6.**
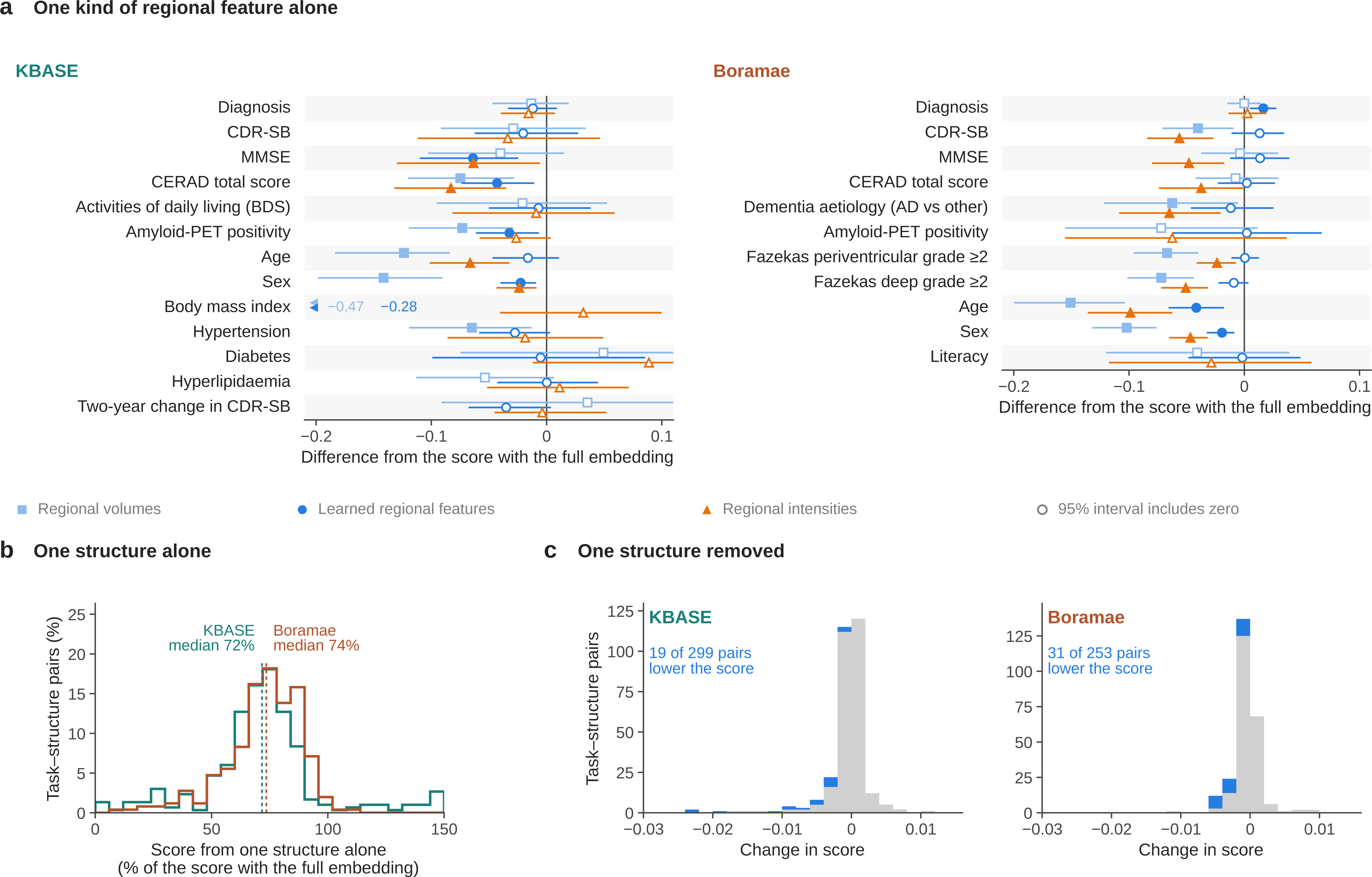
Kinds of regional information and how widely it is shared. **a**, Score of the linear head fitted on one kind of regional feature alone (the volumes, region tokens or image intensities of the 23 structures), as the difference from the score with the full embedding, for the main downstream tasks. Lines, 95% bootstrap CIs; open symbols, CI includes zero; arrowheads with numbers, values beyond the axis. **b**, Score from one structure alone as a percentage of the score with the full embedding (chance = 0), over all pairs of a main downstream task and one of the 23 structures; values beyond the axis are counted in its end bins. **c**, Change in score when one structure is removed, over the same pairs; blue, 95% bootstrap CI excludes zero. In the panels, region tokens are labelled “learned regional features”.

**Supplementary Fig. 7.**
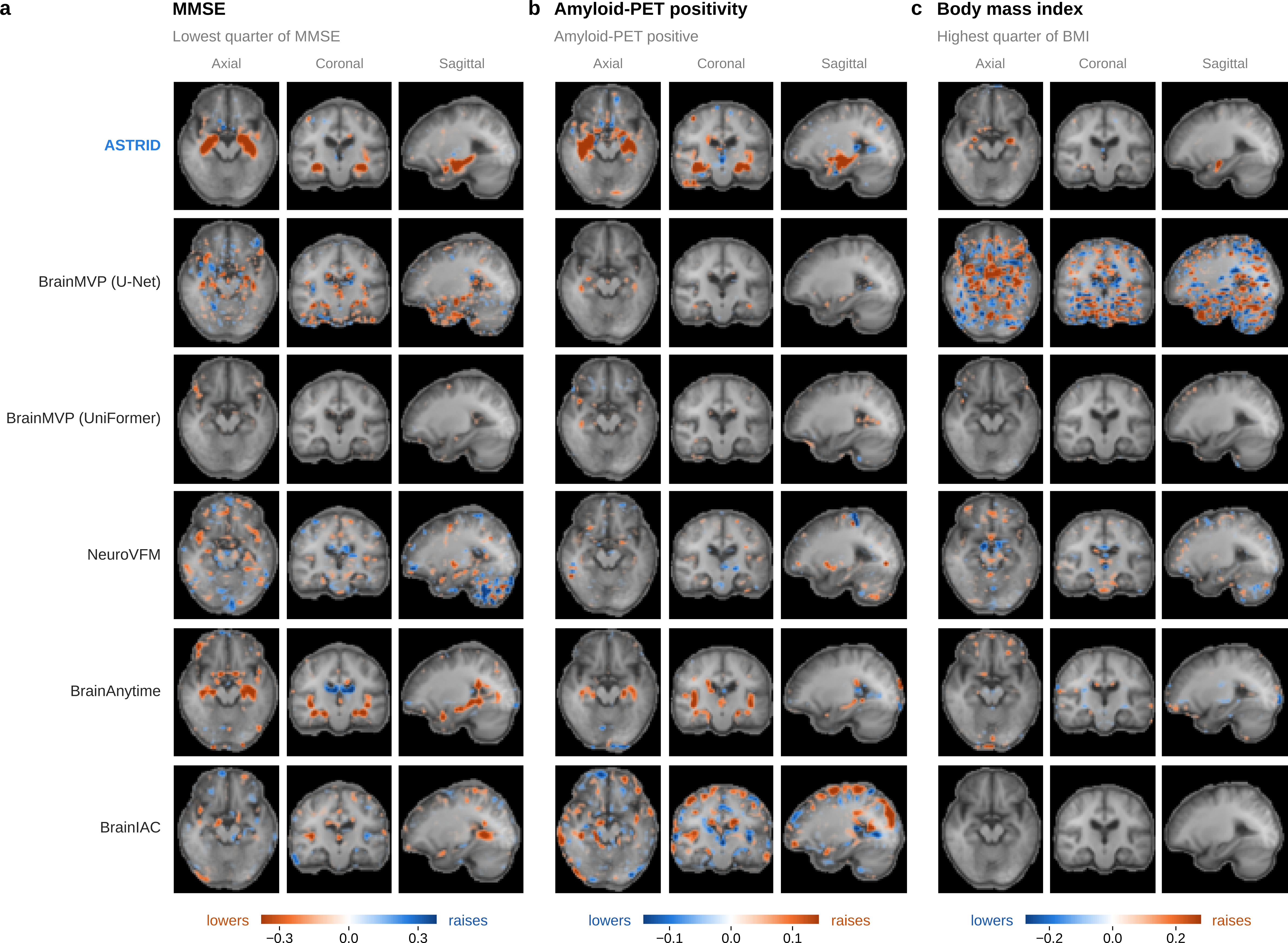
Attribution maps of each model’s linear head. Group-mean attribution maps of the T1w+FLAIR linear head of ASTRID (top row) and of each comparator for **a**, MMSE, in individuals with low MMSE, **b**, amyloid-PET positivity, in amyloid-PET-positive individuals, and **c**, body mass index, in individuals with high body mass index, drawn on the group-mean T1w image (*n* = 20 individuals per group; groups and computation are described in Methods). In **b** and **c**, orange marks image content that raises the prediction and blue content that lowers it; in **a** the colours are reversed, so that orange marks content that lowers the predicted MMSE. Colour bars give the contribution to the prediction per 16 mm cube, in MMSE points (**a**), log-odds of positivity (**b**) and kg m^−2^ (**c**). Each panel has one colour scale shared by all models, and values below a tenth of the scale are not shown. The axial (*z* = −16 mm), coronal (*y* = −20 mm) and sagittal (*x* = −28 mm) sections pass through the hippocampus; image left is the participant’s right in axial and coronal sections, and anterior is to the left in sagittal sections.

**Supplementary Fig. 8.**
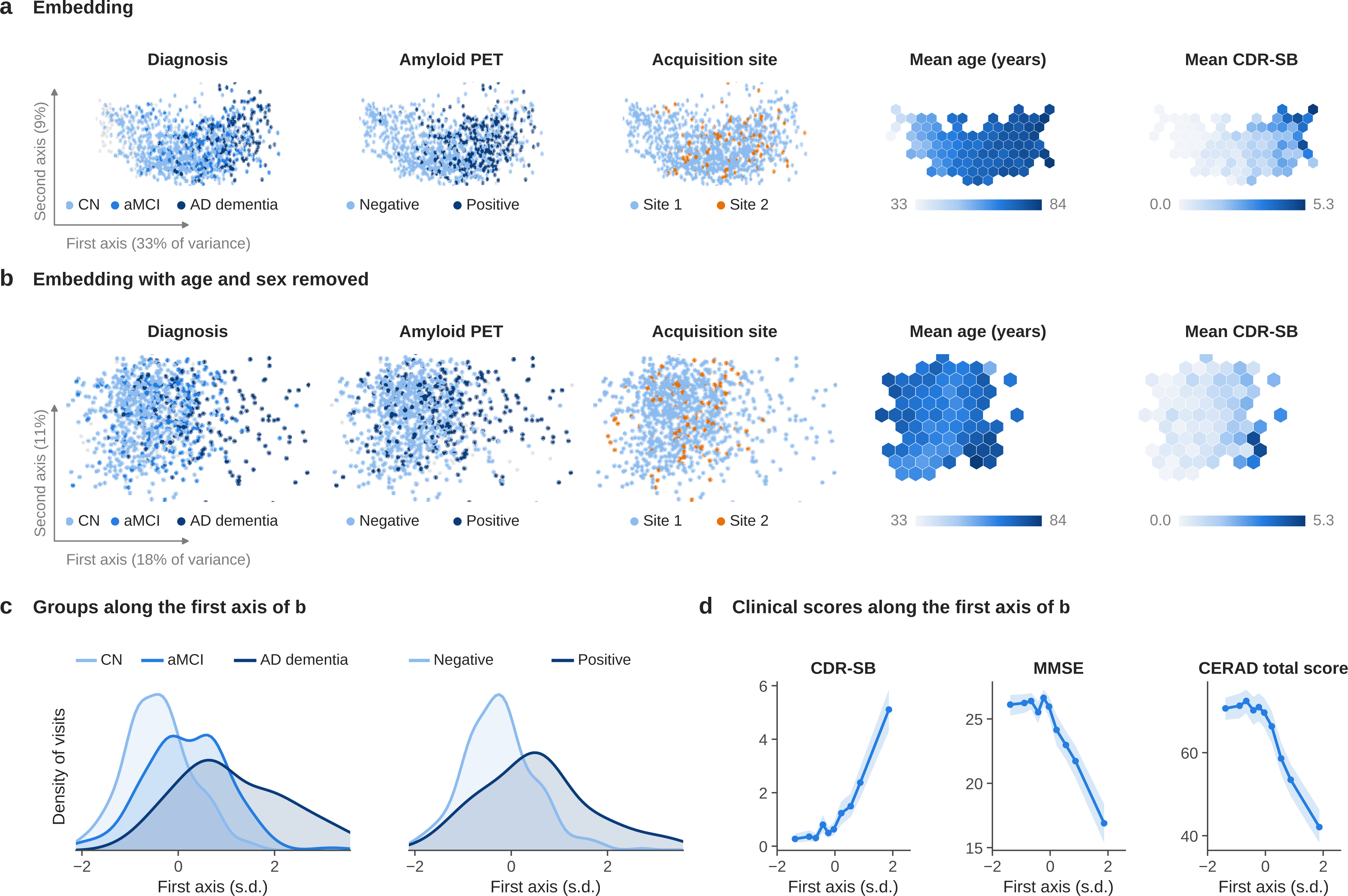
Main axes of the ASTRID embedding in KBASE. **a**, First two principal components of the ASTRID (T1w+FLAIR) embeddings of 1,147 visits from 569 individuals. Points, one per visit (grey, label missing); hexagons, mean of the visits in each cell (at least five visits). **b**, As **a**, after the part of the embedding explained by age and sex was removed. **c**, Distribution of visits along the first axis of **b**, by diagnosis and by amyloid-PET status. **d**, Mean clinical score in tenths of the visits along the same axis; bands, 95% bootstrap CIs. Axes are in standard deviations (s.d.) of the first axis. AD, Alzheimer’s disease; aMCI, amnestic mild cognitive impairment; CDR-SB, Clinical Dementia Rating sum of boxes; CN, cognitively normal.

**Supplementary Fig. 9.**
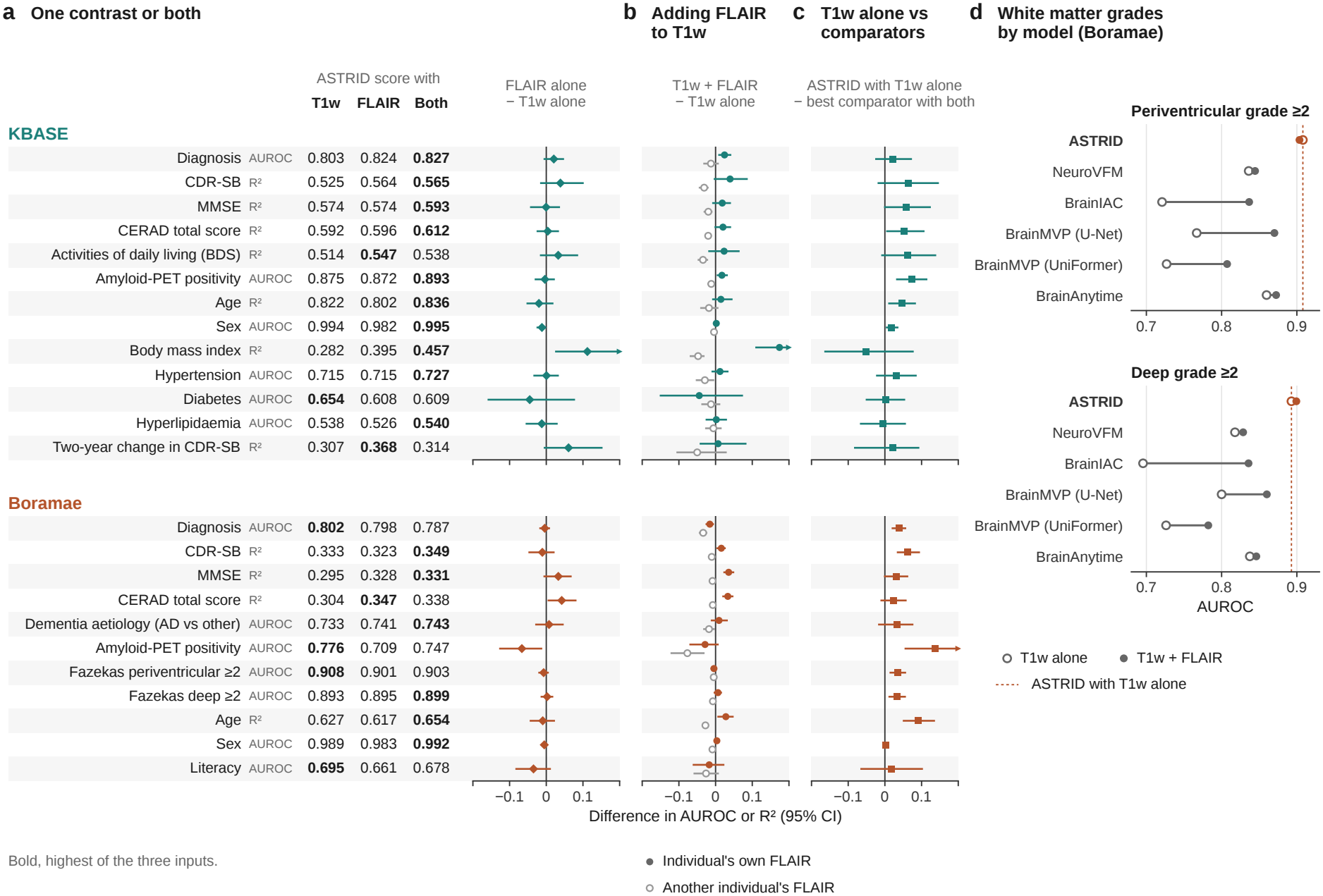
T1w alone, FLAIR alone or both. Main downstream tasks of both cohorts; differences with 95% bootstrap CIs (arrow head, CI beyond the axis). **a**, ASTRID’s score with the T1w pass alone, the FLAIR pass alone and both (bold, highest of the three), and FLAIR alone minus T1w alone. **b**, Change from T1w alone when FLAIR is added: the individual’s own FLAIR (filled) or that of another individual of the same split (open; mean of five replacements). **c**, ASTRID with T1w alone minus the best comparator given both contrasts. **d**, The periventricular and deep grades of the Fazekas scale in Boramae for each model with T1w alone (open) and with both contrasts (filled); dashed line, ASTRID with T1w alone.

**Supplementary Table 1.**
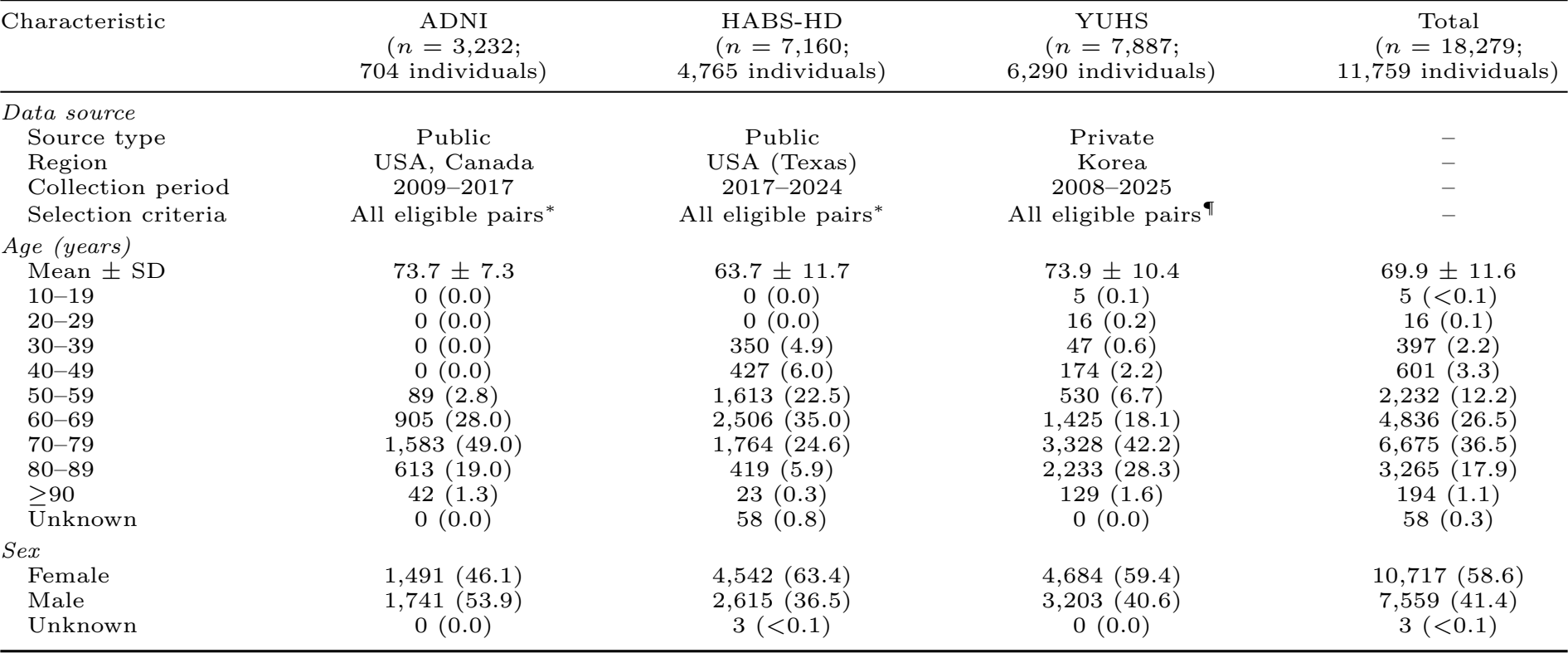
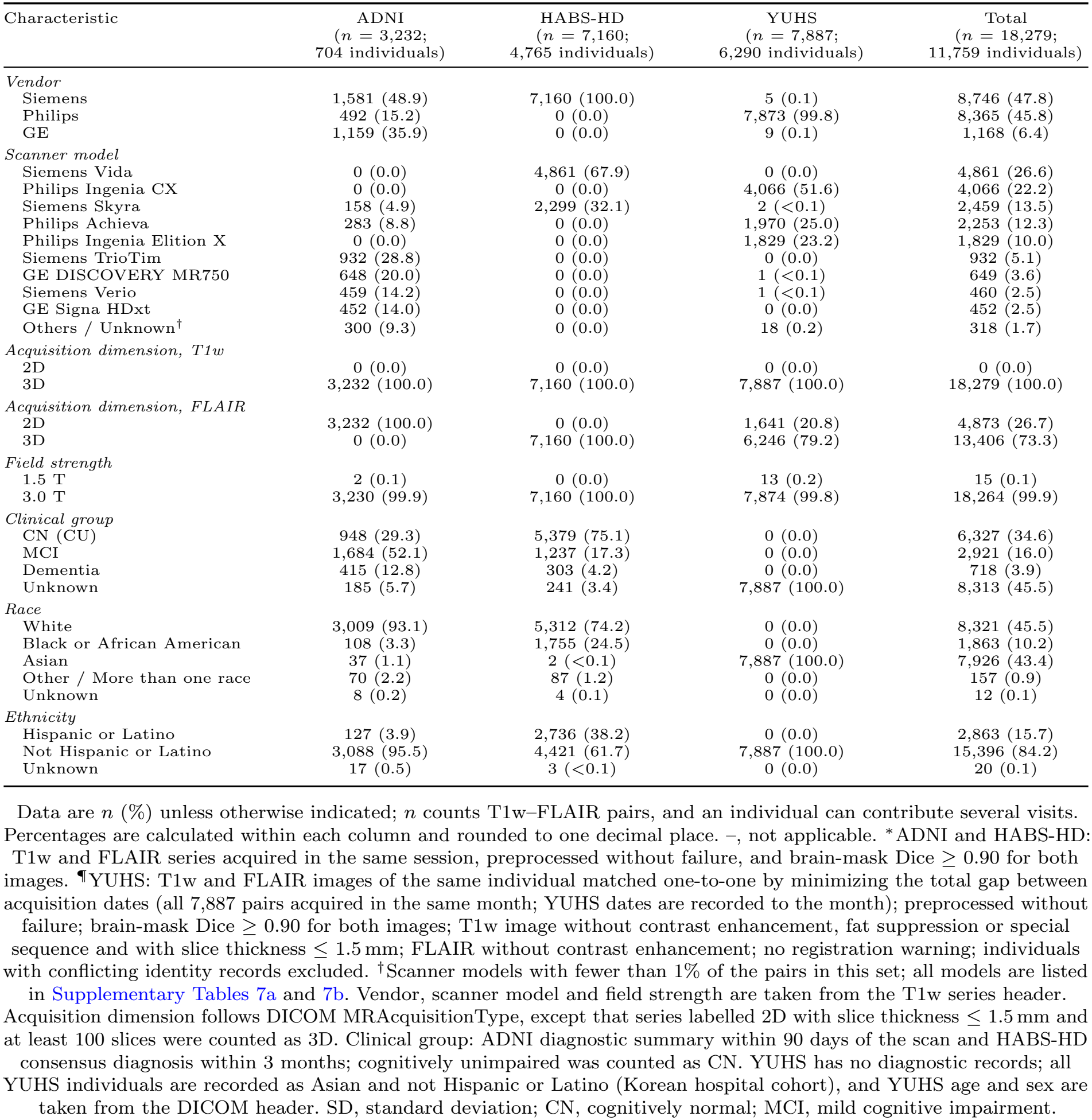
Data sources and characteristics of the internal dataset, by cohort.

**Supplementary Table 2.**
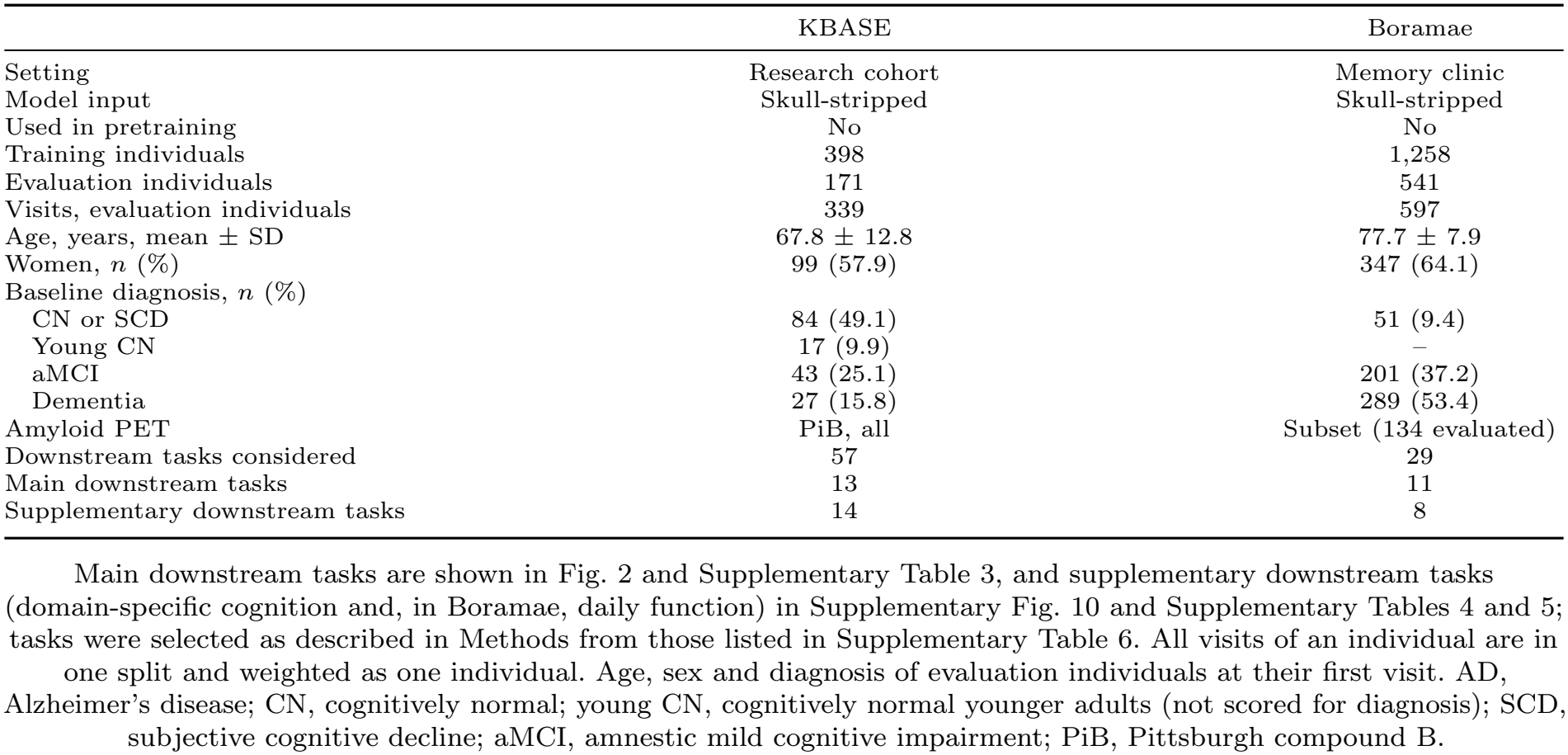
Evaluation cohorts.

**Supplementary Table 3.**
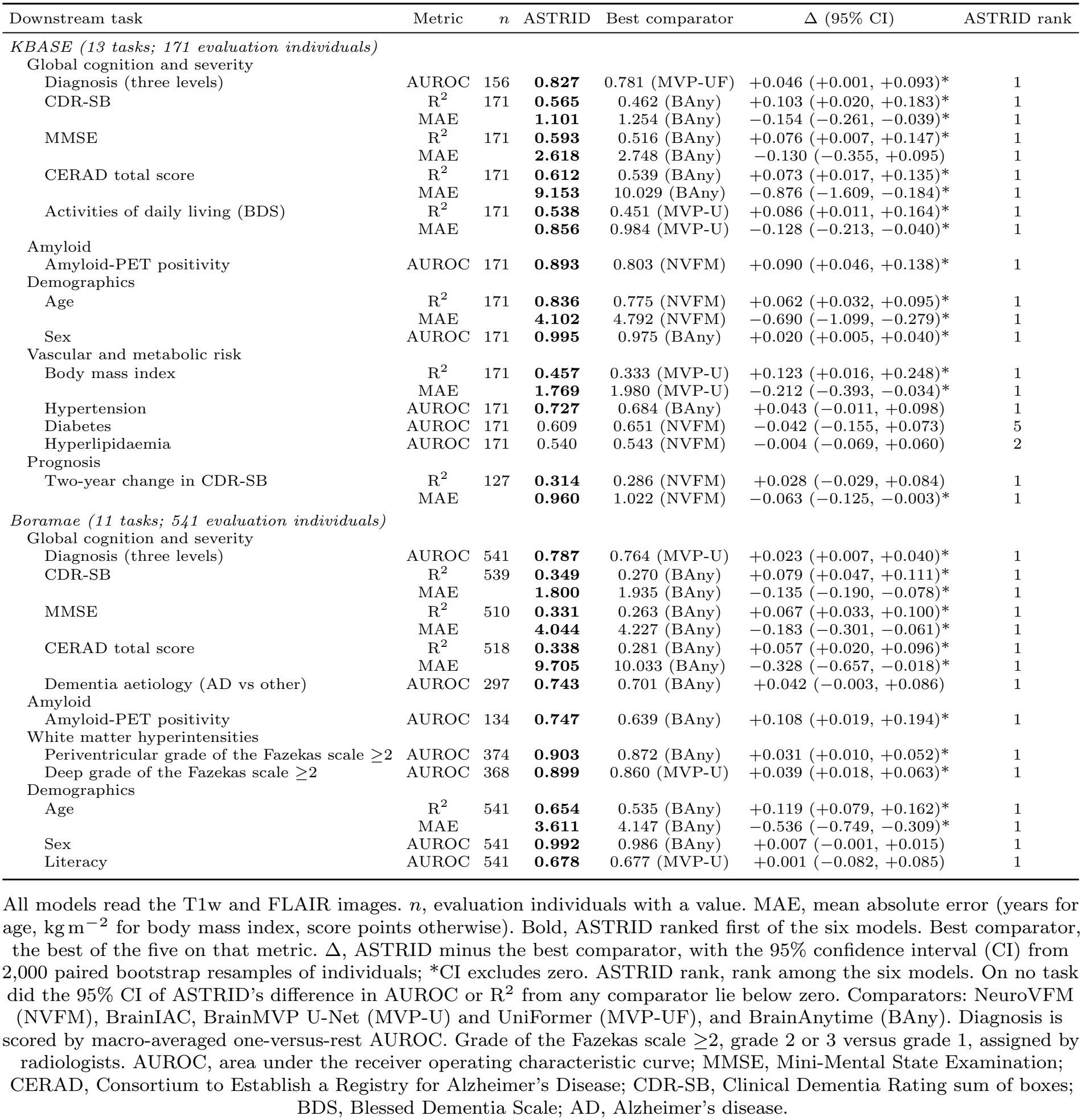
Main downstream tasks: ASTRID and the best of five comparators.

## Supplementary Methods

### Composition of the internal dataset

The three cohorts differed in age and composition (Supplementary Table 1). HABS-HD participants were younger (63.7 *±* 11.7 years) than those of ADNI (73.7 *±* 7.3) and YUHS (73.9 *±* 10.4), predominantly cognitively normal (75.1%) and ethnically diverse (24.5% Black or African American, 38.2% Hispanic or Latino). ADNI was dominated by mild cognitive impairment (52.1%), and YUHS, a Korean hospital cohort, had no diagnostic records, so that 45.5% of pairs had no diagnosis. Images were acquired on 20 scanner models from three vendors, 99.9% of them at 3.0 T. Vendor was largely confounded with cohort: all HABS-HD images were acquired on Siemens scanners and 99.8% of YUHS images on Philips scanners, whereas ADNI spanned all three vendors. All T1w images were 3D acquisitions with slice thickness of 0.7–1.5 mm. FLAIR protocols varied more: FLAIR was acquired in 2D with 3–6 mm slices in ADNI, in 3D with 1.0–1.2 mm slices in HABS-HD, and in either mode in YUHS (20.8% 2D; 1.0–5.0 mm), so that 26.7% of pairs had 2D FLAIR. Because the same scanner model ran different protocols at different sites, acquisition parameters are reported for each scanner model within each cohort (Supplementary Tables 7a and 7b).

### Preprocessing quality control

For every case the pipeline recorded, without stopping processing, the Dice coefficient between the positive voxels of the registered image and the template brain (flag below 0.85, review below 0.90), the Dice coefficient of the registered HD-BET mask, the Dice coefficient between the FLAIR and T1w masks after pair registration, transform scaling and reflection, and the brain volume lost to the crop. An output contract (grid size, spacing, orientation, and mean 0 and standard deviation 1 within the positive voxels) was checked for every case, and a violation stopped the run. Visits entered the dataset only if both images had a registered-brain Dice coefficient of at least 0.90 (Methods, Cohorts and splits). Preprocessing used Python 3.10.14, SimpleITK 2.5.6, NumPy 1.26.4, nibabel 5.4.2 and PyTorch 2.13.0 in a fixed Docker image.

### Reference atlas

Where a fixed parcellation was needed, we used CerebrA [48], in which the cortical and subcortical labels of the Mindboggle-101 atlas [49] were registered nonlinearly to the same ICBM 2009c nonlinear symmetric template and corrected manually (102 regions, 51 per hemisphere; mni_icbm152_CerebrA_tal_nlin_sym_09c). Because the atlas and our template share one space, it was transferred to the model grid once, by the fixed crop and resampling of the preprocessing, without registration. Unlike the segmentation targets above, CerebrA is identical for every scan; it was used only as a fixed-atlas reference during model development. The template (mni_icbm152_nlin_sym_09c, NIfTI release) and CerebrA (mni_icbm152_CerebrA_tal_nlin_sym_09c.nii) were obtained from the McConnell Brain Imaging Centre (nist.mni.mcgill.ca).

### Design principles in detail

The four components of the name ASTRID correspond to specific elements of the architecture, objectives and embedding (Fig. 1c).

### Atlas guidance

(i) All volumes are registered to the ICBM 2009c nonlinear symmetric MNI152 template [31, 32], so that every position of the model grid denotes approximately the same anatomical location across scans. (ii) The segmentation objective *L*_seg_ trains the network to delineate 48 regions of a standard parcellation derived from FastSurfer [29], which requires its features to encode where structures are, not only how tissue looks. (iii) In the embedding, the network’s own predicted segmentation serves as an individual-specific atlas: learned features, volumes and intensities are summarized within each predicted region, and white matter is summarized in fixed blocks of the template grid. Unlike a fixed atlas, the predicted segmentation adapts to each individual’s anatomy, including atrophy and enlarged ventricles, and is available for every scan, including scans without labels.

### Shared tokens

(i) T1w and FLAIR images are processed by the same weights. (ii) At the 16 mm level the brain is represented by 1,200 tokens with learned positional embeddings; because the grid is in template space, each token is tied to approximately the same anatomical location across individuals and contrasts, and self-attention relates these locations to each other. (iii) In the embedding, decoder features are pooled into one token per anatomical region (48 region tokens of 16 channels each, a fixed projection of the 32-channel 2 mm decoder map), giving every scan, in either contrast, a representation with the same structure and meaning. The longitudinal objectives use a table of the same form, computed with a learned projection instead of the fixed one (Longitudinal objectives, below).

### Representation

(i) After pretraining the network is frozen, and every scan is described once by a single embedding (Methods, Embedding), computed from the complete volume with no hidden blocks and cached; no part of the network is fine-tuned for any clinical question. (ii) The embedding is organized by anatomy: region tokens, region volumes and regional intensities are indexed by the 48 predicted regions, white matter blocks by fixed positions of the template grid, and only the global vector summarizes the whole brain. Because each feature has an anatomical location, heads can be refitted on the features of one structure or with one structure removed (Methods, Regional contribution analysis). (iii) Each clinical question is answered by a linear head on this embedding, so that one representation serves every downstream task, its quality is measured without task-specific adaptation, and a new question requires only labels for that question.

### Intermodal disentanglement

ASTRID does not contain an explicit factorization module; separation of shared and contrast-specific information is encouraged by four design choices. (i) Contrast identity enters the network only through a learned modality vector *e_m_* added at 2 mm, so that contrast-specific information has a dedicated, low-dimensional entry point. (ii) The T1w and FLAIR passes of a visit share one segmentation target and, where a lesion map is available, one lesion target, which requires the anatomical representation to be recoverable identically from either contrast. (iii) The cross-contrast objective *L*_other_ requires each pass to predict the other contrast; contrast-specific appearance must therefore be generated from the shared anatomy by the output heads rather than stored in a contrast-specific representation. (iv) In the longitudinal objectives, token tables are standardized within each contrast by subtracting the contrast mean and dividing by its spread, which removes the contrast-specific component explicitly so that only differences between individuals remain. The contribution of each contrast to the frozen embedding was examined at the level of tasks (Methods, Analysis of the two contrasts).

### Network architecture in detail

#### Input and stem

The input is a volume *x ∈* R^160×192×160^ on the 1 mm grid, together with a binary map *h* marking voxels hidden from the encoder during pretraining (*h* = 0 when embeddings are computed). Because a convolutional network requires a complete grid, hidden voxels are not removed as in a masked autoencoder but set to zero, and *h* is supplied as a second channel, [*x ⊙* (1 *− h*), *h*]. A 3^3^ convolution at 1 mm (8 channels) is followed by group normalization [50] (eight groups, here and throughout), a SiLU activation and a stride-2 3^3^ convolution to 2 mm (32 channels). Only this single thin convolution operates at 1 mm. A learned modality vector *e_m_ ∈* R^32^, *m ∈ {*T1w, FLAIR*}*, is then added at every 2 mm position.

#### Encoder

Three stages at 2, 4 and 8 mm, with 32, 160 and 320 channels, contain 2, 3 and 4 residual blocks. Each block computes *z* + *f*_2_(*f*_1_(*z*)), where *f_i_* is group normalization, SiLU and a 3^3^ convolution; the second convolution is initialized to zero, so that each block starts as the identity. Stages are joined by group normalization, SiLU and a stride-2 3^3^ convolution. The outputs of the 2 mm and 4 mm stages, *s*_2_ *∈* R^32×80×96×80^ and *s*_4_ *∈* R^160×40×48×40^, are stored as skip connections before downsampling.

#### Transformer bottleneck

The 8 mm map *u ∈* R^320×20×24×20^ is averaged over 2 × 2 × 2 positions to the 16 mm grid and flattened into 10 × 12 × 10 = 1,200 tokens of dimension 320, to which a learned positional embedding is added. Six pre-norm transformer layers follow, each consisting of multi-head self-attention (8 heads of dimension 40) and a two-layer perceptron with hidden width 1,280 and GELU activation, each with a residual connection. After a final layer normalization, the tokens are reshaped to the 16 mm grid, copied to the eight 8 mm positions of each cell and added to *u*, so that attention supplements rather than replaces the convolutional features. The result is the deepest map *u*_8_.

#### Decoder

The decoder returns to 4 mm and then to 2 mm. At each level, the coarser map passes through group normalization, SiLU and a 1^3^ convolution that reduces its channels to those of the target level (320 to 160, then 160 to 32), and is upsampled twofold by trilinear interpolation. It is then concatenated with the stored skip connection along the channel dimension, merged by a 3^3^ convolution and refined by one residual block, giving decoder maps *d*_4_ *∈* R^160×40×48×40^ and *d*_2_ *∈* R^32×80×96×80^. The skip connections restore the spatial detail lost on the way to 8 mm, which is required for region boundaries such as those of the hippocampus. The decoder is lighter than the encoder, with one residual block per level, and ends at 2 mm.

#### Output heads

After group normalization and SiLU, 1^3^ convolutions on *d*_2_ produce segmentation logits over 50 classes at 2 mm (50 channels) and, for every 2 mm position, the values of its eight 1 mm voxels of the restored input (8 channels) and of the other contrast (8 channels). During pretraining a further 1^3^ convolution gives the lesion logit at 2 mm (one channel). For the two image outputs, an unfolding operation rearranges each group of eight channels into a 2 × 2 × 2 block, analogous to sub-pixel convolution [51]:

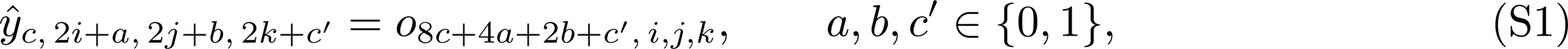

where *o* is the output of the 1^3^ convolution, (*i, j, k*) a 2 mm position and *c* the index of the predicted volume (a single volume, *c* = 0, for each image output). This yields image outputs on the 160 × 192 × 160 grid at 1 mm. Image predictions at 1 mm are therefore made without any decoder stage at 1 mm, the most memory-intensive part of a conventional U-Net.

#### Longitudinal objectives

ASTRID includes additional training-only modules (0.24 million parameters; Supplementary Fig. 3). A pass is summarized as a token table: for each of the 48 regions, the mean of a learned 32-dimensional projection of the 2 mm decoder map *d*_2_, weighted by the predicted probability of the region (without gradient through the probabilities), and one global token, a learned projection of the brain-masked mean of the 8 mm map *u*_8_. Token tables are standardized within contrast, by subtracting the mean table of the passes of that contrast in the batch and dividing each entry (token and channel) by its standard deviation over those passes (batch statistics during training, a running standard deviation at evaluation, with a floor at 10% of the median over entries), so that only individual differences remain. Two terms are added. *Follow* : a predictor (two attention layers, four heads) receives a table, a region embedding and an embedding of the time gap Δ*t* (in years, divided by 5) and predicts the standardized table of the partner pass as a correction added to the input table (its last layer is initialized to zero, so that it starts by predicting no change), with a mean squared-error loss *L*_follow_ and no gradient through the target; only pairs whose target pass had no hidden blocks entered this term. *Interval* : from the difference *δ* between the standardized tables of two passes (second minus first), a two-layer perceptron *g* estimates the gap as Δ^^^*t* = 5 [*g*(*δ*) *− g*(*−δ*)]/2 years, which is antisymmetric under swapping the passes and zero for identical tables, trained with a smooth L1 loss *L*_interval_ against Δ*t*. Pairs were another visit of the same individual in the same contrast (true gap) and the other contrast of the same visit (gap zero). Half of the visits in each batch served as anchors, each paired with a different-day visit of the same individual, resampled every epoch; individuals with a single visit were paired with a copy of the same scan under altered acquisition conditions with gap zero. For the copy, intensities were scaled to 0–1 between the 0.5th and 99.5th percentiles of the non-zero voxels and raised to a power exp(*r*) with *r* uniform between −0.35 and 0.35 (contrast), multiplied by the exponential of a 4 × 5 × 4 grid of normal values of standard deviation 0.2, interpolated trilinearly (bias field), blurred with probability 0.3 by a Gaussian kernel of standard deviation 0.5–1 mm and, with probability 0.5, given Gaussian noise of standard deviation up to 8% of that of the non-zero voxels, and the volume was z-scored again; the image, segmentation and lesion targets of the copy were those of the unaltered scan. Only scan dates were used. The full objective was *L* = *L*_own_ + *L*_other_ + *L*_seg_ + 0.2 *L*_les_ + *λ* (*L*_follow_ + *L*_interval_), with *λ* = min*{*1, 0.5 ‖*∇_d_*_2_ (*L*_own_ + *L*_other_ + *L*_seg_) ‖ / ‖ *∇_d_*_2_ (*L*_follow_ + *L*_interval_) ‖} recomputed for every forward batch and treated as a constant, so that the gradient of the two added terms at the 2 mm decoder map *d*_2_ was at most half that of the own, other and segmentation terms; without this limit, their gradient was about a hundred times larger in a development run and the image objectives stopped improving.

## Supplementary Results

### Domain-specific cognition and daily function

Domain-specific cognitive tests and, in Boramae, measures of daily function were analysed with the same heads, individuals and scoring as the main downstream tasks and are reported here (Supplementary Fig. 10; Supplementary Tables 4 and 5). Tasks were selected by the rules described in Methods (Supplementary Table 6).

In KBASE, ASTRID scored higher than all five comparators on 11 of 14 cognitive tests, with a mean difference of 0.024 from the best comparator. As in the main text, a difference is called supported when its 95% CI excluded zero; on no test was the lead of a comparator supported. ASTRID’s largest differences were for constructional recall (R^2^ 0.520 versus 0.421 for BrainAnytime; difference 0.099, 95% CI 0.031–0.168), Boston naming (0.438 versus 0.357 for BrainAnytime) and word-list recognition (0.407 versus 0.330), of which only the first was supported. Comparators scored higher, without a supported difference, on digit span forward (0.217 versus 0.222 for NeuroVFM), constructional praxis (0.236 versus 0.261 for BrainMVP U-Net) and digit span backward (0.317 versus 0.354 for NeuroVFM). ASTRID had the lowest MAE of the six models on 11 of the 14 tests (all but constructional praxis, Stroop colour–word and digit span backward), with a supported difference for word-list recognition (1.57 versus 1.77 points for BrainAnytime; difference −0.19, 95% CI −0.30 to −0.07) and constructional recall (2.24 versus 2.49; −0.25, −0.41 to −0.09); on no test was its MAE higher than that of the comparator with the lowest error with a supported difference.

In Boramae, ASTRID scored higher than all five comparators on 7 of 8 tasks (mean difference 0.053), and on none was the lead of a comparator supported. Its lead over the best comparator was supported for word-list immediate recall (R^2^ 0.287 versus 0.220 for BrainAnytime; difference 0.067, 95% CI 0.036–0.098), word-list delayed recall (0.327 versus 0.216; 0.111, 0.076–0.150), constructional recall (0.307 versus 0.221 for BrainMVP U-Net; 0.086, 0.045–0.131), activities of daily living on the Barthel index (0.267 versus 0.202 for BrainMVP U-Net; 0.065, 0.028–0.110) and instrumental activities of daily living (Lawton scale; 0.356 versus 0.303 for NeuroVFM; 0.054, 0.013–0.099); ASTRID also ranked first for category fluency and Boston naming. A comparator scored higher on Trail Making B (0.210 versus 0.234 for NeuroVFM), without a supported difference. ASTRID had the lowest MAE of the six models on 7 of the 8 tasks, with a supported difference for word-list immediate recall (3.34 versus 3.50 points for BrainAnytime; difference −0.17, 95% CI −0.25 to −0.08), word-list delayed recall (1.36 versus 1.46; −0.11, −0.15 to −0.07), constructional recall (1.99 versus 2.13 for BrainMVP U-Net; −0.13, −0.20 to −0.07) and activities of daily living on the Barthel index (1.59 versus 1.67 for NeuroVFM; −0.08, −0.13 to −0.04). In both cohorts, the largest differences included tests of memory (constructional recall in both cohorts and word-list recall in Boramae), for which the hippocampus was among the structures that stood out in the regional analysis (Supplementary Fig. 5).

**Supplementary Fig. 10.**
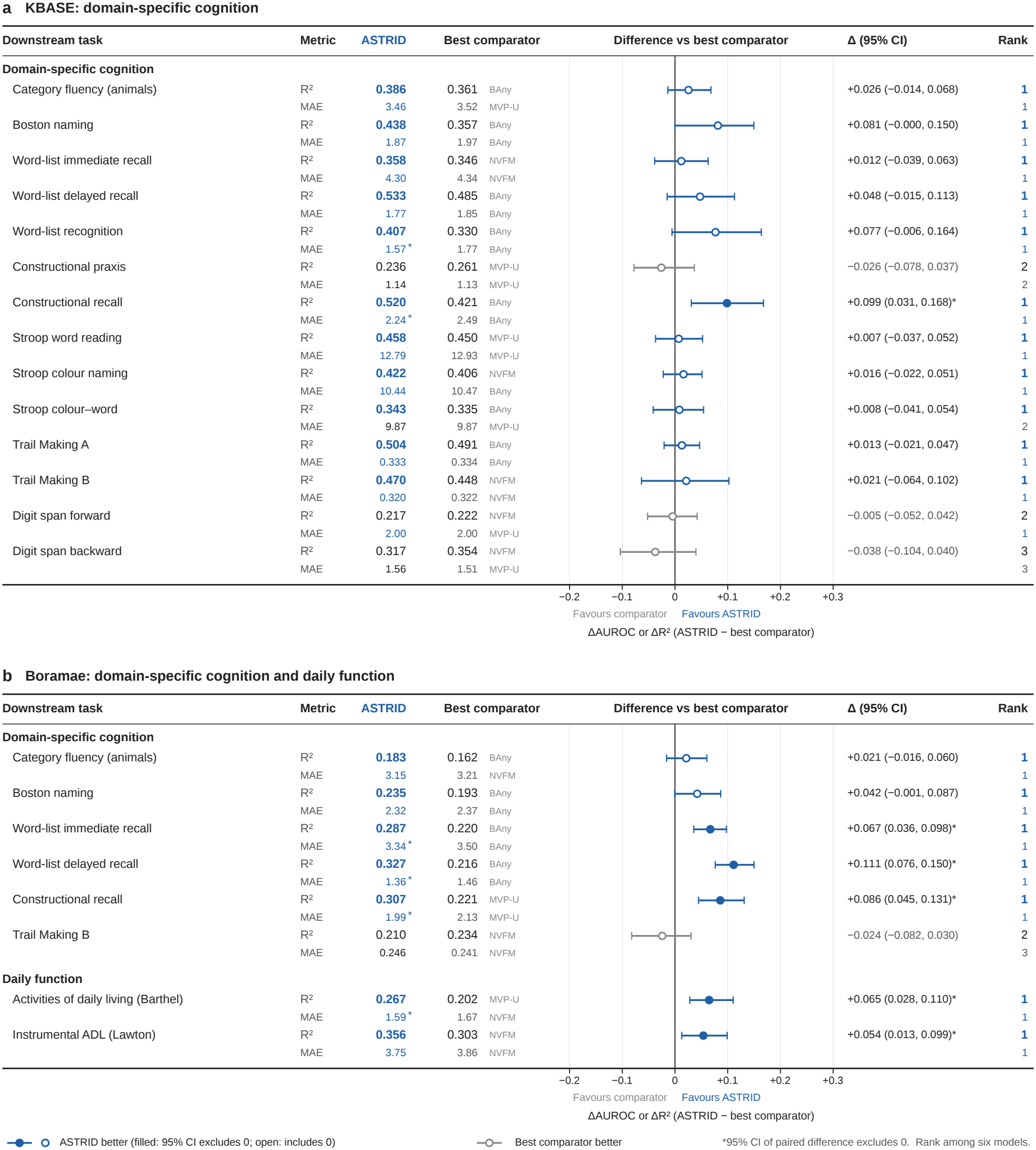
Domain-specific cognition and daily function. **a**, KBASE. **b**, Boramae memory clinic. Layout and symbols as in Fig. 2. Values are listed in Supplementary Tables 4 and 5.

**Supplementary Table 4.** Domain-specific cognition in KBASE (398 training and 171 evaluation individuals)

| Downstream task | Metric | *n* | ASTRID | Best comparator | Δ (95% CI) | ASTRID rank |
|---|---|---|---|---|---|---|
| Domain-specific cognition |  |  |  |  |  |  |
| Category fluency (animals) | R<sup>2</sup> | 171 | **0.386** | 0.361 (BAny) | +0.026 (−0.014, +0.068) | 1 |
|  | MAE |  | **3.462** | 3.518 (MVP-U) | −0.056 (−0.202, +0.089) | 1 |
| Boston naming | R<sup>2</sup> | 171 | **0.438** | 0.357 (BAny) | +0.081 (−0.000, +0.150) | 1 |
|  | MAE |  | **1.874** | 1.965 (BAny) | −0.091 (−0.209, +0.025) | 1 |
| Word-list immediate recall | R<sup>2</sup> | 171 | **0.358** | 0.346 (NVFM) | +0.012 (−0.039, +0.063) | 1 |
|  | MAE |  | **4.304** | 4.345 (NVFM) | −0.041 (−0.262, +0.170) | 1 |
| Word-list delayed recall | R<sup>2</sup> | 171 | **0.533** | 0.485 (BAny) | +0.048 (−0.015, +0.113) | 1 |
|  | MAE |  | **1.767** | 1.845 (BAny) | −0.078 (−0.201, +0.046) | 1 |
| Word-list recognition | R<sup>2</sup> | 171 | **0.407** | 0.330 (BAny) | +0.077 (−0.006, +0.164) | 1 |
|  | MAE |  | **1.575** | 1.767 (BAny) | −0.192 (−0.303, −0.074)* | 1 |
| Constructional praxis | R<sup>2</sup> | 171 | 0.236 | 0.261 (MVP-U) | −0.026 (−0.078, +0.037) | 2 |
|  | MAE |  | 1.144 | 1.128 (MVP-U) | +0.016 (−0.036, +0.064) | 2 |
| Constructional recall | R<sup>2</sup> | 171 | **0.520** | 0.421 (BAny) | +0.099 (+0.031, +0.168)* | 1 |
|  | MAE |  | **2.237** | 2.490 (BAny) | −0.253 (−0.413, −0.093)* | 1 |
| Stroop word reading | R<sup>2</sup> | 171 | **0.458** | 0.450 (MVP-U) | +0.007 (−0.037, +0.052) | 1 |
|  | MAE |  | **12.789** | 12.935 (MVP-U) | −0.145 (−0.719, +0.405) | 1 |
| Stroop colour naming | R<sup>2</sup> | 171 | **0.422** | 0.406 (NVFM) | +0.016 (−0.022, +0.051) | 1 |
|  | MAE |  | **10.437** | 10.474 (BAny) | −0.037 (−0.456, +0.367) | 1 |
| Stroop colour–word | R<sup>2</sup> | 170 | **0.343** | 0.335 (BAny) | +0.008 (−0.041, +0.054) | 1 |
|  | MAE |  | 9.873 | 9.870 (MVP-U) | +0.003 (−0.499, +0.524) | 2 |
| Trail Making A | R<sup>2</sup> | 166 | **0.504** | 0.491 (BAny) | +0.013 (−0.021, +0.047) | 1 |
|  | MAE |  | **0.333** | 0.334 (BAny) | −0.001 (−0.016, +0.014) | 1 |
| Trail Making B | R<sup>2</sup> | 91 | **0.470** | 0.448 (NVFM) | +0.021 (−0.064, +0.102) | 1 |
|  | MAE |  | **0.320** | 0.322 (NVFM) | −0.003 (−0.028, +0.022) | 1 |
| Digit span forward | R<sup>2</sup> | 171 | 0.217 | 0.222 (NVFM) | −0.005 (−0.052, +0.042) | 2 |
|  | MAE |  | **1.995** | 2.003 (MVP-U) | −0.008 (−0.118, +0.087) | 1 |
| Digit span backward | R<sup>2</sup> | 170 | 0.317 | 0.354 (NVFM) | −0.038 (−0.104, +0.040) | 3 |
|  | MAE |  | 1.555 | 1.506 (MVP-U) | +0.049 (−0.030, +0.132) | 3 |

Heads were fitted on training individuals and scored on evaluation individuals; all models read the T1w and FLAIR images. *n*, evaluation individuals with a value. MAE, mean absolute error (score points; log seconds for the timed tests). Bold, ASTRID ranked first of the six models. Best comparator, the best of the five on that metric (NVFM, NeuroVFM; BAny, BrainAnytime; MVP-U, BrainMVP U-Net). Δ, ASTRID minus the best comparator, with the 95% confidence interval (CI) from 2,000 paired bootstrap resamples of individuals; \*CI excludes zero. ASTRID rank, rank among the six models. Timed tests were log-transformed.

**Supplementary Table 5.** Domain-specific cognition and daily function in the Boramae memory clinic (1,258 training and 541 evaluation individuals)

| Downstream task | Metric | *n* | ASTRID | Best comparator | Δ (95% CI) | ASTRID rank |
|---|---|---|---|---|---|---|
| Domain-specific cognition |  |  |  |  |  |  |
| Category fluency (animals) | R<sup>2</sup> | 517 | **0.183** | 0.162 (BAny) | +0.021 (−0.016, +0.060) | 1 |
|  | MAE |  | **3.149** | 3.211 (NVFM) | −0.062 (−0.156, +0.034) | 1 |
| Boston naming | R<sup>2</sup> | 517 | **0.235** | 0.193 (BAny) | +0.042 (−0.001, +0.087) | 1 |
|  | MAE |  | **2.318** | 2.371 (BAny) | −0.052 (−0.123, +0.018) | 1 |
| Word-list immediate recall | R<sup>2</sup> | 517 | **0.287** | 0.220 (BAny) | +0.067 (+0.036, +0.098)* | 1 |
|  | MAE |  | **3.335** | 3.500 (BAny) | −0.165 (−0.248, −0.079)* | 1 |
| Word-list delayed recall | R<sup>2</sup> | 517 | **0.327** | 0.216 (BAny) | +0.111 (+0.076, +0.150)* | 1 |
|  | MAE |  | **1.358** | 1.464 (BAny) | −0.106 (−0.147, −0.065)* | 1 |
| Constructional recall | R<sup>2</sup> | 516 | **0.307** | 0.221 (MVP-U) | +0.086 (+0.045, +0.131)* | 1 |
|  | MAE |  | **1.991** | 2.126 (MVP-U) | −0.135 (−0.203, −0.066)* | 1 |
| Trail Making B | R<sup>2</sup> | 326 | 0.210 | 0.234 (NVFM) | −0.024 (−0.082, +0.030) | 2 |
|  | MAE |  | 0.246 | 0.241 (NVFM) | +0.004 (−0.005, +0.013) | 3 |
| Daily function |  |  |  |  |  |  |
| Activities of daily living (Barthel) | R<sup>2</sup> | 539 | **0.267** | 0.202 (MVP-U) | +0.065 (+0.028, +0.110)* | 1 |
|  | MAE |  | **1.588** | 1.673 (NVFM) | −0.085 (−0.130, −0.036)* | 1 |
| Instrumental ADL (Lawton) | R<sup>2</sup> | 537 | **0.356** | 0.303 (NVFM) | +0.054 (+0.013, +0.099)* | 1 |
|  | MAE |  | **3.749** | 3.858 (NVFM) | −0.109 (−0.258, +0.036) | 1 |

Heads were fitted on training individuals and scored on evaluation individuals; all models read the T1w and FLAIR images. *n*, evaluation individuals with a value. MAE, mean absolute error (score points; log seconds for the timed tests). Bold, ASTRID ranked first of the six models. Best comparator, the best of the five on that metric (NVFM, NeuroVFM; BAny, BrainAnytime; MVP-U, BrainMVP U-Net). Δ, ASTRID minus the best comparator, with the 95% confidence interval (CI) from 2,000 paired bootstrap resamples of individuals; \*CI excludes zero. ASTRID rank, rank among the six models. Category fluency is reported although ASTRID’s R<sup>2</sup> was below 0.2 (Methods). ADL, activities of daily living.

**Supplementary Table 6.** Downstream tasks considered and whether and where each is reported.

| Domain | Downstream tasks | Reported |
|---|---|---|
| *KBASE (57 tasks)* |  |  |
| Global cognition and sever-ity | Diagnosis (three levels), CDR-SB, MMSE, CERAD total score, activ-ities of daily living (BDS) | Main text |
|  | CDR global, CDR memory box | Not reported (ii) |
| Domain-specific cognition | 14 tests (Supplementary Table 4) | Supplementary |
| Mood and subjective com-plaints | Subjective memory complaints (SMCQ), CES-D, Hamilton depression rating, state and trait anxiety (STAI), sleep quality (PSQI), Geriatric Depression Scale | Not reported (i) |
| Amyloid | Amyloid-PET positivity (global cortical SUVR > 1.4) | Main text |
| White matter lesions (LST-AI) | Total, frontal, temporal, parietal and occipital lesion volume; lesion number; volume-adjusted lesion number; mean lesion size; posterior and left shares | Not reported (iii) |
| Demographics | Age, sex | Main text |
|  | Years of education | Not reported (i) |
| Vascular and metabolic risk | Body mass index, hypertension, diabetes, hyperlipidaemia | Main text |
|  | Vascular risk factor count, fasting glucose, HbA1c, LDL and HDL cholesterol, triglycerides, homocysteine | Not reported (i) |
| Prognosis | Two-year change in CDR-SB | Main text |
|  | Two-year change in MMSE, CERAD total score and word-list recall | Not reported (i) |
| *Boramae (29 tasks)* |  |  |
| Global cognition and sever-ity | Diagnosis (three levels), CDR-SB, MMSE, CERAD total score, demen-tia aetiology | Main text |
|  | CDR global | Not reported (ii) |
| Domain-specific cognition | Category fluency, Boston naming, word-list immediate and delayed recall, constructional recall, Trail Making B | Supplementary |
|  | Constructional praxis, word-list recognition, Trail Making A | Not reported (i) |
| Daily function | Activities of daily living (Barthel), instrumental activities of daily living (Lawton) | Supplementary |
| Mood | Short Geriatric Depression Scale | Not reported (i) |
| Amyloid | Amyloid-PET positivity | Main text |
| White matter hyperinten-sities | Periventricular and deep grades of the Fazekas scale ≥2 (versus grade 1) | Main text |
| Demographics | Age, sex, literacy | Main text |
|  | Years of education | Not reported (i) |
| Prognosis | Two-year change in CDR-SB, MMSE, CERAD total score and word-list recall | Not reported (i) |

Rules (Methods): (i) regression task for which ASTRID’s R<sup>2</sup> did not exceed 0.2 (category fluency in Boramae was reported as an exception); (ii) Clinical Dementia Rating represented by its sum of boxes, from which the global and box scores are derived; (iii) KBASE tasks on lesion measures from LST-AI, the tool that produced ASTRID’s lesion pretraining targets. Tasks were selected after the evaluation scores had been inspected. CDR-SB, Clinical Dementia Rating sum of boxes; BDS, Blessed Dementia Scale; SMCQ, Subjective Memory Complaints Questionnaire; CES-D, Center for Epidemiologic Studies Depression Scale; STAI, State–Trait Anxiety Inventory; PSQI, Pittsburgh Sleep Quality Index; SUVR, standardized uptake value ratio.

**Supplementary Table 7a.** MR acquisition parameters of the internal dataset: 3D T1w images, by scanner model.

| Scanner model | *n* | TR<br>(ms) | TE<br>(ms) | TI<br>(ms) | Field<br>(T) | Flip<br>angle<br>(°) | In-plane<br>spacing<br>(mm) | Slice<br>thickness<br>(mm) | Bandwidth<br>(Hz/px) |
|---|---|---|---|---|---|---|---|---|---|
| *ADNI* |  |  |  |  |  |  |  |  |  |
| Siemens TrioTim | 932 | 2300 | 2.91–2.98 | 900 | 3.0 | 9 | 1.00–1.05 | 1.2 | 238–240 |
| GE DISCOVERY MR750 | 648 | 7.29–7.71 | 3.02–3.20 | 400 | 3.0 | 11 | 1.02–1.05 | 1.2 | 244 |
| Siemens Verio | 459 | 2000–2300 | 2.93–2.99 | 900 | 3.0 | 9 | 0.97–1.09 | 1.2 | 238–240 |
| GE Signa HDxt | 452 | 6.98–9.39 | 2.85–3.94 | 400–600 | 1.5–3.0 | 8–11 | 0.94–1.02 | 1.2 | 122–244 |
| Philips Achieva | 283 | 6.69–6.81 | 3.12–3.17 | – | 3.0 | 9 | 1.00 | 1.2 | 241 |
| Siemens Skyra | 158 | 2300 | 2.97–2.98 | 900 | 3.0 | 9 | 1.00–1.02 | 1.2 | 240 |
| Philips Intera | 121 | 6.74–6.82 | 3.12–3.16 | – | 3.0 | 9 | 1.00 | 1.2 | 241 |
| Philips Ingenia | 57 | 6.78–6.80 | 3.15–3.16 | – | 3.0 | 9 | 1.00 | 1.2 | 241 |
| GE DISCOVERY MR750w | 30 | 7.65 | 3.10 | 400 | 3.0 | 11 | 1.02 | 1.2 | 244 |
| GE SIGNA HDx | 29 | 6.98 | 2.85 | 400 | 3.0 | 11 | 1.02 | 1.2 | 244 |
| Philips GEMINI | 23 | 6.77 | 3.13–3.14 | – | 3.0 | 9 | 1.00 | 1.2 | 241 |
| Siemens Prisma fit | 15 | 2300 | 2.98 | 900 | 3.0 | 9 | 1.00 | 1.2 | 240 |
| Siemens Prisma | 10 | 2300 | 2.98 | 900 | 3.0 | 9 | 1.00 | 1.2 | 240 |
| Siemens Biograph mMR | 7 | 2300 | 2.96–2.98 | 900 | 3.0 | 9 | 1.00 | 1.2 | 238–241 |
| Philips Achieva dStream | 4 | 6.74–6.76 | 3.14–3.15 | – | 3.0 | 9 | 1.00 | 1.2 | 241 |
| Philips Ingenuity | 4 | 6.77 | 3.14 | – | 3.0 | 9 | 1.00 | 1.2 | 241 |
| *HABS-HD* |  |  |  |  |  |  |  |  |  |
| Siemens Vida | 4,861 | 2300 | 2.91–2.98 | 900 | 3.0 | 9 | 0.99–1.17 | 1.0–1.2 | 238 |
| Siemens Skyra | 2,299 | 2150–2300 | 2.93–3.20 | 900 | 3.0 | 9 | 1.05 | 1.2 | 240 |
| *YUHS* |  |  |  |  |  |  |  |  |  |
| Philips Ingenia CX | 4,066 | 3.77–9.92 | 1.68–5.13 | – | 3.0 | 8–10 | 0.21–1.00 | 1.0–1.2 | 142–723 |
| Philips Achieva | 1,970 | 6.43–9.93 | 3.00–5.10 | – | 1.5–3.0 | 8–10 | 0.22–1.25 | 0.9–1.5 | 139–271 |
| Philips Ingenia Elition X | 1,829 | 3.49–9.91 | 1.57–4.61 | – | 3.0 | 8–10 | 0.34–1.25 | 0.7–1.2 | 142–723 |
| GE SIGNA Premier | 8 | 6.49–6.51 | 2.76–2.78 | 600 | 3.0 | 8 | 0.47 | 1.0 | 122 |
| Philips Ingenia | 8 | 9.72–9.90 | 4.59–4.60 | – | 3.0 | 8 | 0.50 | 1.0 | 143–152 |
| Siemens Prisma fit | 2 | 600–2290 | 4–19 | 1280<sup>‡</sup> | 3.0 | 8–120 | 0.43–0.49 | 0.9–1.0 | 200–425 |
| Siemens Skyra | 2 | 1600–2060 | 2.87–3.08 | 900–1200 | 3.0 | 9 | 0.36–0.45 | 0.8–1.0 | 255–260 |
| GE DISCOVERY MR750 | 1 | 8.22 | 3.22 | 450 | 3.0 | 12 | 0.94 | 1.0 | 244 |
| Siemens Verio | 1 | 767 | 11 | – | 3.0 | 120 | 0.98 | 1.0 | 630 |

Rows are grouped by cohort; each row is one scanner model in one cohort, because the same model runs a different protocol at each site. Values are min–max over all scans acquired on that model in that cohort; –, not recorded in the DICOM header. In-plane pixel spacing was identical in both in-plane directions for every model. The number of scans sums to the total of the set (18,279). <sup>‡</sup>Not recorded in the header of some scans; the range covers the scans that record it. TR, repetition time; TE, echo time; TI, inversion time; T, tesla.

**Supplementary Table 7b.**
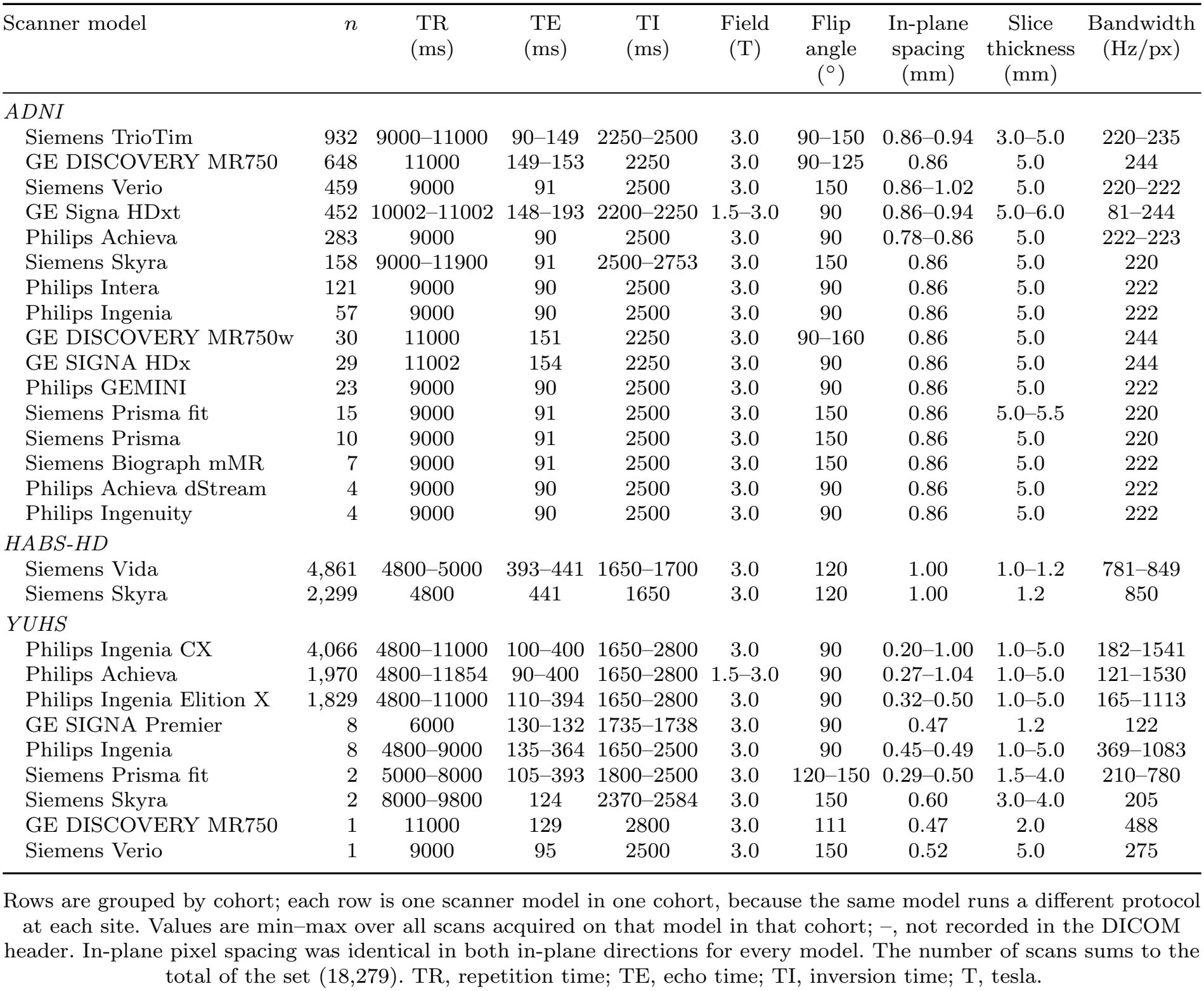
MR acquisition parameters of the internal dataset: FLAIR images, by scanner model.

**Supplementary Table 8.** Effect of each design component of ASTRID in the pretraining cohorts (ablations)

| Component or single change | Effect | Size |
|---|---|---|
| *Components of the reported model* |  |  |
| Segmentation objective (removed in the test) | Worse | Age 0.20–0.33 y; ADNI AUROC 0.045–0.058 (3/3 seeds) |
| Longitudinal objectives (added in the test) | Better (age) | Age 0.025–0.088 y (2/3 seeds resolved) |
| Stem at 1 mm and stages at 2, 4 and 8 mm<sup>†</sup> | Better | Cortical thickness error 0.003–0.005 mm lower (3/3 seeds); WMH volume and grade better (3/3 seeds); T1w age 0.10 y (2/3 seeds resolved); diagnosis AUROC within 0.004 |
| Stage widths and depths; six transformer layers<sup>†‡</sup> | Better | Segmentation Dice 0.006 higher; lesion Dice 0.002–0.007 higher (FLAIR); hidden-tissue error 5–7% and cross-contrast error 2–4% lower (3/3 seeds) |
| 20 epochs (vs 10)<sup>†‡</sup> | Better | Segmentation Dice 0.005 higher; lesion Dice 0.005–0.008 (FLAIR) and 0.008–0.012 (T1w) higher; image errors 5–8% lower (3/3 seeds) |
| Bias-field augmentation (intensity shading) of the input<sup>†</sup> | Less sensitive | Features moved 0.49–0.61 times as far when the bias field of an image was removed (3/3 seeds)<sup>§</sup>. Down-stream scores unchanged: age 0.04 y lower (1/3 seeds resolved); diagnosis AUROC within 0.003; thickness error within 0.001 mm. Validation lesion Dice 0.007–0.012 lower (FLAIR)<sup>‡</sup> |
| *Further single changes on the development network* |  |  |
| Whole network ×5 | Better | Age 0.05–0.07 y; WMH 0.006–0.016; thickness 0.014–0.020 |
| 4 mm stage ×2 width | Better | WMH 0.006–0.010; HABS-HD thickness 0.006 |
| 8 mm stage ×2 width | WMH only | 0.012–0.017 (regional task) |
| 16 mm stage ×2 width | Worse | HABS-HD AUROC 0.014–0.021; T1w age 0.06 y |
| 2 mm stem width or depth | No change |  |
| 0 or 8 transformer layers (vs 4) | No gain | 0: worse T1w WMH; 8: worse regional thickness |
| 30 or 60 epochs (vs 10) | No gain | 60 epochs: age 0.13–0.17 y worse |
| 25% of training images | No change | Within seed variation |
| 50% of segmentation labels | No change |  |
| 25% of segmentation labels | T1w age only | 0.065 y worse (both seeds) |

The first block lists the components of the reported model, each with the single change that examined it. The second block lists further single changes examined on the development network. Effects are those of the change made. Unless marked, experiments were run on a development network of the same design with a 2 mm stem and stages at 4, 8 and 16 mm, to which the stage resolutions of the second block refer. <sup>†</sup>Compared between networks with the 1 mm stem, each choice changed alone with the same seeds (the stem itself against the 2 mm-stem network with the same objectives). <sup>‡</sup>Pretraining objectives at the last epoch on every fourth validation visit of the pretraining cohorts, on images without the bias-field augmentation (mean segmentation Dice in ADNI, lesion Dice in ADNI and HABS-HD, image errors in all three cohorts), same direction in all three seeds; cross-validated downstream scores were not computed for these comparisons. <sup>§</sup>Displacement of the global vector and region tokens between a stored image and the same image after N4 bias-field correction, relative to the spread between individuals, as the ratio between networks trained with and without the bias-field augmentation (10 epochs); 100 healthy training and validation individuals each of ADNI and HABS-HD. Two to three seeds per variant. A change is reported as better or worse when paired bootstrap CIs over individuals excluded zero and the difference exceeded the seed-to-seed range of the development network. Pooled cross-validation over training and validation individuals of ADNI and HABS-HD; evaluation cohorts were not used. WMH, white matter hyperintensity.

**Supplementary Table 9.** How anatomy and multiple contrasts are used and how a scan is summarized in ASTRID and related brain MRI foundation models.

| Model | Role of anatomy | Multiple contrasts | Scan-level representation |
|---|---|---|---|
| BrainIAC [10] | None | Each sequence as a separate scan | First encoder token |
| NeuroVFM [19] | None | Volumes of a study encoded together | Average of output tokens |
| BrainMVP [17] | None | Cross-sequence reconstruction | Average of output tokens |
| BrainAnytime [18] | Atlas chooses which regions are masked | MRI and amyloid-PET, cross-modal distillation | Class token |
| BrainSegFounder [16] | Segmentation as the downstream task | As required by the segmentation task | Segmentation head |
| **ASTRID** | Dense segmentation target; pre-dicted atlas defines the coordi-nates of the embedding | Shared weights, modality vector, shared label and lesion maps, cross-contrast prediction | 48 region tokens with regional tables |

Summarized from the original publications and released code. For the four models compared with ASTRID, the scan-level representation is the one used in our comparison; BrainMVP was evaluated with its U-Net and UniFormer backbones (Methods). BrainSegFounder is listed for its design and was not evaluated.

## References

[1] Frisoni, G. B., Fox, N. C., Jack, C. R., Scheltens, P. & Thompson, P. M. The clinical use of structural MRI in Alzheimer disease. Nature Reviews Neurology 6, 67–77 (2010).

[2] Wardlaw, J. M., Smith, E. E., Biessels, G. J. et al. Neuroimaging standards for research into small vessel disease and its contribution to ageing and neurodegeneration. The Lancet Neurology 12, 822–838 (2013).

[3] Fischl, B., Salat, D. H., Busa, E. et al. Whole brain segmentation: automated labeling of neuroanatomical structures in the human brain. Neuron 33, 341–355 (2002).

[4] Fischl, B. FreeSurfer. NeuroImage 62, 774–781 (2012).

[5] Cole, J. H. & Franke, K. Predicting age using neuroimaging: innovative brain ageing biomarkers. Trends in Neurosciences 40, 681–690 (2017).

[6] Cole, J. H., Poudel, R. P. K., Tsagkrasoulis, D. et al. Predicting brain age with deep learning from raw imaging data results in a reliable and heritable biomarker. NeuroImage 163, 115–124 (2017).

[7] Jack, C. R., Bernstein, M. A., Fox, N. C. et al. The Alzheimer’s Disease Neuroimaging Initiative (ADNI): MRI methods. Journal of Magnetic Resonance Imaging 27, 685–691 (2008).

[8] Crane, P. K., Carle, A., Gibbons, L. E. et al. Development and assessment of a composite score for memory in the Alzheimer’s Disease Neuroimaging Initiative (ADNI). Brain Imaging and Behavior 6, 502–516 (2012).

[9] Byun, M. S., Yi, D., Lee, J. H. et al. Korean Brain Aging Study for the early diagnosis and prediction of Alzheimer’s disease: Methodology and baseline sample characteristics. Psychiatry Investigation 14, 851–863 (2017).

[10] Tak, D., Garomsa, B. A., Zapaishchykova, A. et al. A generalizable foundation model for analysis of human brain MRI. Nature Neuroscience 29, 945–956 (2026).

[11] Bommasani, R., Hudson, D. A., Adeli, E., et al. On the opportunities and risks of foundation models. arXiv preprint arXiv:2108.07258 (2021).

[12] Chen, T., Kornblith, S., Norouzi, M. & Hinton, G. A simple framework for contrastive learning of visual representations. Proceedings of the 37th International Conference on Machine Learning (ICML), PMLR 119, 1597–1607 (2020).

[13] Kaczmarek, E., Szeto, J., Nichyporuk, B. & Arbel, T. Building a general SimCLR self-supervised foundation model across neurological diseases to advance 3D brain MRI diagnoses. arXiv preprint arXiv:2509.10620 (2025).

[14] He, K. et al. Masked autoencoders are scalable vision learners. Proceedings of the IEEE/CVF Conference on Computer Vision and Pattern Recognition (CVPR) 16000–16009 (2022).

[15] Munk, A., Ambsdorf, J., Llambias, S. & Nielsen, M. AMAES: Augmented masked autoencoder pretraining on public brain MRI data for 3D-native segmentation. arXiv preprint arXiv:2408.00640 (2024).

[16] Cox, J., Liu, P., Stolte, S. E. et al. BrainSegFounder: Towards 3D foundation models for neuroimage segmentation. Medical Image Analysis 97, 103301 (2024).

[17] Rui, S. et al. Multi-modal vision pre-training for medical image analysis. Proceedings of the IEEE/CVF Conference on Computer Vision and Pattern Recognition (CVPR) 5164–5174 (2025). ArXiv:2410.10604.

[18] Yang, G. et al. BrainAnytime: anatomy-aware cross-modal pretraining for brain image analysis with arbitrary modality availability. Medical Image Computing and Computer Assisted Intervention – MICCAI 2026, Lecture Notes in Computer Science 160880, 55–65 (2026).

[19] Kondepudi, A. et al. Health system learning enables generalist neuroimaging models. Nature Medicine 32, 2831–2837 (2026).

[20] Caron, M. et al. Emerging properties in self-supervised vision transformers. Proceedings of the IEEE/CVF International Conference on Computer Vision (ICCV) 9650–9660 (2021).

[21] Wu, Y. et al. BrainDINO: A brain MRI foundation model for generalizable clinical representation learning. arXiv preprint arXiv:2604.27277 (2026).

[22] Alain, G. & Bengio, Y. Understanding intermediate layers using linear classifier probes. arXiv preprint arXiv:1610.01644 (2016).

[23] Glocker, B., Robinson, R., Castro, D. C., Dou, Q. & Konukoglu, E. Machine learning with multi-site imaging data: An empirical study on the impact of scanner effects. arXiv preprint arXiv:1910.04597 (2019).

[24] Fortin, J.-P., Cullen, N., Sheline, Y. I. et al. Harmonization of cortical thickness measurements across scanners and sites. NeuroImage 167, 104–120 (2018).

[25] Mazher, M., Parker, G. J. M. & Alexander, D. C. Towards generalisable foundation models for brain MRI. npj Imaging 4, 55 (2026).

[26] Gordaliza, P. M., Banus, J., et al. From 100,000+ images to winning the first brain MRI foundation model challenges: Sharing lessons and models. arXiv preprint arXiv:2601.13166 (2026).

[27] O’Bryant, S. E., Johnson, L. A., Barber, R. C. et al. The Health & Aging Brain among Latino Elders (HABLE) study methods and participant characteristics. Alzheimer’s & Dementia: Diagnosis, Assessment & Disease Monitoring 13, e12202 (2021).

[28] Ronneberger, O., Fischer, P. & Brox, T. U-Net: Convolutional networks for biomedical image segmentation. Medical Image Computing and Computer-Assisted Intervention (MICCAI) 234–241 (2015).

[29] Henschel, L. et al. FastSurfer – a fast and accurate deep learning based neuroimaging pipeline. NeuroImage 219, 117012 (2020).

[30] Wiltgen, T., McGinnis, J., Schlaeger, S. et al. LST-AI: a deep learning ensemble for accurate MS lesion segmentation. NeuroImage: Clinical 42, 103611 (2024).

[31] Fonov, V. S., Evans, A. C., McKinstry, R. C., Almli, C. R. & Collins, D. L. Unbiased nonlinear average age-appropriate brain templates from birth to adulthood. NeuroImage 47, S102 (2009).

[32] Fonov, V., Evans, A. C., Botteron, K. et al. Unbiased average age-appropriate atlases for pediatric studies. NeuroImage 54, 313–327 (2011).

[33] Erion, G., Janizek, J. D., Sturmfels, P., Lundberg, S. M. & Lee, S.-I. Improving performance of deep learning models with axiomatic attribution priors and expected gradients. Nature Machine Intelligence 3, 620–631 (2021).

[34] Lowekamp, B. C., Chen, D. T., Ibáñez, L. & Blezek, D. The design of SimpleITK. Frontiers in Neuroinformatics 7, 45 (2013).

[35] Yaniv, Z., Lowekamp, B. C., Johnson, H. J. & Beare, R. SimpleITK image-analysis notebooks: a collaborative environment for education and reproducible research. Journal of Digital Imaging 31, 290–303 (2018).

[36] Isensee, F., Schell, M., Pflueger, I. et al. Automated brain extraction of multisequence MRI using artificial neural networks. Human Brain Mapping 40, 4952–4964 (2019).

[37] Mattes, D., Haynor, D. R., Vesselle, H., Lewellen, T. K. & Eubank, W. PET-CT image registration in the chest using free-form deformations. IEEE Transactions on Medical Imaging 22, 120–128 (2003).

[38] Cicek O., Abdulkadir, A., Lienkamp, S. S., Brox, T. & Ronneberger, O. 3D U-Net: Learning dense volumetric segmentation from sparse annotation. Medical Image Computing and Computer-Assisted Intervention (MICCAI) 424–432 (2016).

[39] Dosovitskiy, A., Beyer, L., Kolesnikov, A., et al. An image is worth 16×16 words: Transformers for image recognition at scale. International Conference on Learning Representations (ICLR) (2021).

[40] Chen, J., Lu, Y., Yu, Q., et al. TransUNet: Transformers make strong encoders for medical image segmentation. arXiv preprint arXiv:2102.04306 (2021).

[41] Milletari, F., Navab, N. & Ahmadi, S.-A. V-Net: Fully convolutional neural networks for volumetric medical image segmentation. Fourth International Conference on 3D Vision (3DV) 565–571 (2016).

[42] Tustison, N. J., Avants, B. B., Cook, P. A. et al. N4ITK: improved N3 bias correction. IEEE Transactions on Medical Imaging 29, 1310–1320 (2010).

[43] Loshchilov, I. & Hutter, F. Decoupled weight decay regularization. International Conference on Learning Representations (ICLR) (2019).

[44] Hoerl, A. E. & Kennard, R. W. Ridge regression: biased estimation for nonorthogonal problems. Technometrics 12, 55–67 (1970).

[45] Pedregosa, F., Varoquaux, G., Gramfort, A. et al. Scikit-learn: Machine learning in Python. Journal of Machine Learning Research 12, 2825–2830 (2011).

[46] Efron, B. & Tibshirani, R. J. An Introduction to the Bootstrap (Chapman & Hall, New York, 1993).

[47] Paszke, A., Gross, S., Massa, F. et al. PyTorch: An imperative style, high-performance deep learning library. Advances in Neural Information Processing Systems (NeurIPS) 32 (2019).

[48] Manera, A. L., Dadar, M., Fonov, V. & Collins, D. L. CerebrA, registration and manual label correction of Mindboggle-101 atlas for MNI-ICBM152 template. Scientific Data 7, 237 (2020).

[49] Klein, A. & Tourville, J. 101 labeled brain images and a consistent human cortical labeling protocol. Frontiers in Neuroscience 6, 171 (2012).

[50] Wu, Y. & He, K. Group normalization. Proceedings of the European Conference on Computer Vision (ECCV) 3–19 (2018).

[51] Shi, W., Caballero, J., Huszár, F., et al. Real-time single image and video super-resolution using an efficient sub-pixel convolutional neural network. Proceedings of the IEEE Conference on Computer Vision and Pattern Recognition (CVPR) 1874–1883 (2016).

